# Multi-omics profiling of pancreatic cancer in South African patients

**DOI:** 10.64898/2026.12.14.26370433

**Authors:** Sinegugu Dubazana, Sharol Ngwenya, Nganea Nangammbi, Phelelani Mpangase, Nnenna Elebo, Previn Naicker, John Cardeano, Dupe Ojo, Monde Ntwasa, Thomas Marumo, John Devar, Jones A.O. Omoshoro-Jones, Luiz Fernando Zerbini, Silvano Piazza, Sindisiwe Buthelezi, Stefano Cacciatore, Ekene Emmanuel Nweke

## Abstract

**Background:** Pancreatic ductal adenocarcinoma (PDAC) remains under-characterised in African populations, and integrated multi-omics data from African patients are scarce. We profiled archival formalin-fixed paraffin-embedded (FFPE) tissues from South African patients and integrated genomics, transcriptomics and proteomics profiles to characterise tumour biology.

**Methods:** Matched tumour and normal FFPE tissues from 11 patients with PDAC of the pancreatic head underwent whole-exome sequencing, RNA sequencing and data-independent acquisition-parallel accumulation-serial fragmentation proteomics. Proteomic profiling was extended to 19 paired PDAC patients, including these 11. Three periampullary tumours were analysed as an exploratory comparison group. The three layers were integrated with Multi-Omics Factor Analysis (MOFA+) and compared with The Cancer Genome Atlas pancreatic adenocarcinoma (TCGA PAAD) cohort.

**Results:** *KRAS* hotspot mutations were detected in 5 of 11 PDAC tumours, all of which were microsatellite stable, and two tumours showed intermediate microsatellite instability (MSI). Length-aware paired DESeq2 analysis identified 485 differentially expressed genes, and upregulated genes were enriched for extracellular matrix (ECM) organisation, ECM-receptor interaction and focal adhesion. Immune deconvolution showed nominally lower lymphoid and higher fibroblast-associated signals, but no feature remained significant after false discovery rate correction. In the 19-patient proteomics cohort, 97 proteins were dysregulated. Reactome enrichment of the complete significant protein lists identified FDR-significant ECM organisation, elastic fibre formation and collagen-related pathways among upregulated proteins, and immune and platelet pathways among downregulated proteins. MOFA+ resolved five latent factors and two exploratory patient groups that were sensitive to sample exclusion, and no loading-ranked candidate was shared by all three layers. In an exploratory comparison, five FDR-significant pathway terms derived from recurrently mutated genes were shared with TCGA-PAAD, all related to ECM, collagen and laminin biology. No *KRAS* hotspot variant was detected in the three periampullary tumours, which showed hypothesis-generating mucin-related expression terms.

**Conclusions:** This exploratory multi-omics study of South African patients describes ECM-associated transcriptomic and proteomic changes and heterogeneous immune estimates in a small PDAC cohort. These results lay the groundwork for further ancestry-diverse research to confirm potential genetic characteristics and elucidate their clinical significance.

## 1. Introduction

Pancreatic cancer, particularly pancreatic ductal adenocarcinoma (PDAC), which accounts for around 90% of cases, is the seventh leading cause of cancer-related deaths globally and is expected to become the second leading cause in Western countries [1]. Due to late diagnosis in over 80% of cases, PDAC has a poor 5-year survival rate of just 13% [2]. In 2022, there were 510,992 new global cases and 467,409 deaths, with Southern Africa reporting 2,841 new cases and 2,422 deaths [3]. By 2040, Africa is projected to experience a 114.1% increase in cases and deaths [5]. This projected spike in Africa highlights that socioeconomic disparities, population growth, improved life expectancy, limited diagnostic tools, late-stage detection, and restricted access to therapies will likely drive both incidence and mortality upward. Beyond PDAC, malignancies arising in the periampullary region, including the ampulla of Vater, distal bile duct and adjacent duodenum, share overlapping clinical presentations but exhibit distinct histological and molecular characteristics. Among these, ampullary carcinomas are relatively rare, with an estimated annual incidence of 0.5-0.9 cases per 100,000 individuals, and are broadly classified into intestinal and pancreatobiliary subtypes [6].

Activating mutations in *KRAS* represent one of the initial gene alterations linked to PDAC development, followed by *CDKN2A* inactivation and disruptions in *TP53* and *SMAD4* at later stages [7,8]. However, the extensive range of other mutated genes beyond these four primary drivers underscores the significant heterogeneity within these tumours [9]. Beyond its direct effects on tumour cells, oncogenic KRAS signalling can promote tumour–stroma communication and suppress antitumour immune responses [10,11]. These interactions link tumour genetics to the dense, fibrotic and immunosuppressive tumour microenvironment (TME) of PDAC, highlighting the importance of examining genomic alterations alongside stromal and immune programmes [12,13].

In the United States, comparative analysis of pancreatic tumours from Black and White patients identified 1,310 differentially expressed genes, including differences in antigen-presentation genes and programmes associated with programmed cell death protein 1 (PD-1)/programmed death-ligand 1 (PD-L1) signalling. These exploratory findings highlight potential variation in the immune context of PDAC and the importance of examining tumour-associated expression alongside its microenvironment [14]. Integrated proteogenomic studies in PDAC have demonstrated the value of combining these layers to connect genomic alterations with downstream molecular changes [15]. Tissue proteomic research in South African patients of African ancestry has also identified tumour-associated protein alterations, providing a foundation for extending integrated molecular profiling to African cohorts [16]. Exploring multi-omics in pancreatic cancer within African populations is particularly valuable, as it can enhance early detection, uncover diverse risk factors, and guide more personalised treatment strategies [17].

Despite these findings, African populations remain underrepresented in PDAC omics studies, limiting the generalisability of current knowledge [14,18]. In this study, we profiled matched formalin-fixed paraffin-embedded (FFPE) tumour and normal tissues from South African patients with pancreatic cancer using whole-exome sequencing (WES), RNA sequencing (RNA-seq) and Data-Independent Acquisition-Parallel Accumulation-Serial Fragmentation (DIA-PASEF)-based proteomics. The data layers were integrated using multi-omics factor analysis (MOFA+) and compared with The Cancer Genome Atlas pancreatic adenocarcinoma (TCGA-PAAD) cohort.

## 2. Materials and Methods

### 2.1. Ethics Statement and sample retrieval

Ethical clearance was obtained from the Human Research Ethics Committee (HREC) of the University of the Witwatersrand (M240755). With permission from the National Health Laboratory Service and Chris Hani Baragwanath Academic Hospital, FFPE tissue blocks of suitable quality were retrieved from patients diagnosed between January 2017 and December 2022. Eligible patients were aged 18 years or older, self-identified as being of African ancestry, and had a clinically and histologically confirmed diagnosis of PDAC or a periampullary malignancy. Patients receiving chemotherapy or radiotherapy at the time of tissue sampling were excluded. Tissue blocks were cut into 20-µm sections, and tumour and matched normal tissue were separately microdissected from the same slide for each patient. The collected tissues were stored in Eppendorf tubes at room temperature until processing. Tissue sectioning, processing and histological review were conducted under the supervision of an anatomical pathologist.

### 2.2. Genomics analysis

#### 2.2.1. DNA and RNA extraction

For DNA and RNA extraction, FFPE tissue sections (20 µm) were digested overnight at 56 ℃ in ATL buffer with the addition of proteinase K (Qiagen), DNA and RNA were then extracted with the AllPrep DNA/RNA FFPE Kit (Qiagen) according to the manufacturer’s instructions. The DNA concentration was determined using a Qubit system (Thermo Fisher Scientific).

#### 2.2.2. Whole exome sequencing

Whole exome sequencing was conducted at the Centre for Proteomic and Genomic Research (CPGR). Double-stranded DNA concentration was measured on a Qubit Fluorometer (Thermo Fisher Scientific) using the QuantiFluor ONE dsDNA System (Promega). DNA purity was assessed by UV absorbance on a NanoDrop spectrophotometer (Thermo Fisher Scientific), and the A260/280 ratio of all samples was between 1.8 and 2.0. DNA integrity was assessed using the Genomic DNA ScreenTape assay (Agilent Technologies); for FFPE DNA, a DNA Integrity Number (DIN) > 3 was considered suitable for library preparation. DNA samples were then assessed using the Illumina FFPE QC Kit to determine the fragmentation status and the amplification potential of FFPE-extracted gDNA samples. Libraries were prepared and target-enriched using the Illumina DNA Prep with Exome 2.5 Plus Enrichment kit (Twist Bioscience for Illumina Exome 2.5 Panel).

#### 2.2.3. Library preparation, sequencing and data output

WES was performed on an Illumina NovaSeq 6000 using an S2 Reagent Kit v1.5 (200 cycles), generating 2 × 100-bp paired-end reads. Reads were aligned with BWA-MEM to the NCBI RefSeq GRCh38.p14 reference assembly (accession GCF_000001405.40; GCF_000001405.40_GRCh38.p14_genomic.fna). Alignments were coordinate-sorted and indexed with SAMtools v1.22.1, and duplicates were marked with Picard MarkDuplicates v2.26.11. No base-quality-score recalibration step was included. For downstream variant calling, the Twist for Illumina Exome 2.0 Plus target BED (Twist_ILMN_Exome_2.0_Plus_Panel.hg38.bed) was selected following comparison of capture-enrichment metrics. Chromosome names in the BED were converted to the reference’s RefSeq contig identifiers without changing interval coordinates. Somatic variants were called separately for each matched tumour–normal pair using DeepSomatic v1.10.0 through Singularity with the FFPE_WES model. Variants were annotated using Ensembl Variant Effect Predictor (VEP) v101.0 in offline mode with the GRCh38 cache release 101 and the same reference FASTA [19]. SIFT and PolyPhen-2 predictions were included. DeepSomatic PASS variants with HIGH or MODERATE transcript-level impact were retained, with HIGH-impact annotations prioritised where multiple transcript annotations were available. Each alternate allele was audited separately and was required to have interpretable tumour depth ≥10 reads, at least three alternate-supporting reads and VAF ≥5%; a record with a missing required value failed this audit. Matched-normal depth, alternate-read count and VAF were exported for each call, but normal support was not used as a separate automatic exclusion threshold. A gene-level exclusion list targeting selected repetitive/paralogous families and large or complex genes was subsequently applied (**Table S1**); exclusion was not considered proof that an individual variant was artefactual. *KRAS* hotspot records were assessed using tumour and matched-normal depth and allele-support fields, and depth at four *KRAS* hotspot loci was checked in all 14 tumour–normal pairs; this site-specific check does not establish callability across the full gene or the complete hotspot region. The median of the mean target depths across the 28 WES specimens was 116×. After variant– and gene-level filtering, a binary gene-by-patient mutation matrix was generated for the 11 PDAC tumours. The 30 genes altered in the largest number of patients were displayed as an Oncoprint using a Seaborn heatmap; rows represented genes, columns represented patients, and filled cells indicated mutation presence.

#### 2.2.4. Microsatellite instability analysis

Microsatellite instability (MSI) was assessed from paired tumour–normal whole-exome sequencing (WES) data using the paired msi mode of MSIsensor-pro [20]. The project microsatellite reference list (tools/microsatellites.list) was used. Matched duplicate-marked tumour and normal BAM files were analysed with a minimum coverage threshold of 20 reads (–c 20) and four threads (–b 4). The MSI score was calculated as the percentage of evaluated microsatellite sites classified as unstable in the tumour relative to the matched normal sample. Scores were grouped as microsatellite stable (MSS; <5%), MSI-intermediate (5–<20%) or MSI-high (≥20%) for exploratory interpretation; these study-defined flags were not clinically calibrated for this capture design and were not considered diagnostic classifications. Variants in the mismatch-repair (MMR) genes MLH1, MSH2, MSH6 and PMS2, together with EPCAM and the additional repair genes PMS1, MLH3 and MSH3, were reviewed using available consequence annotations and matched-normal evidence. Variant annotations alone were not considered sufficient to establish MMR deficiency.

### 2.3. RNA sequencing and Transcriptomics analysis

#### 2.3.1. RNA quality control

RNA concentrations ranged from 13.0 to 97.0 ng/µl, A260/280 ratios from 1.84 to 2.06, RIN values from 1.3 to 2.6 and DV200 values from 36.3% to 70.0%, so all samples met the DV200 ≥ 30% criterion.

#### 2.3.2. RNA sequencing data processing

RNA sequencing was conducted at the CPGR. With a target yield of ≥50 million paired-end reads per sample, libraries were sequenced on Illumina systems to generate 2 × 150-bp paired-end reads. Raw-read quality was assessed using FastQC, and residual adaptor sequences and low-quality bases were removed using Trimmomatic. Transcript abundance was quantified from the trimmed reads against an Ensembl v108 human transcriptome reference using Salmon v1.9.0 [21]. Gene-level expression matrices were assembled from the per-sample Salmon gene-level quantification files (*.quant.genes.sf), with transcripts per million (TPM) values and estimated read counts extracted separately from the TPM and NumReads fields. Version suffixes were removed from Ensembl gene identifiers. The initial matrices comprised 60,609 genes across 28 samples, representing tumour and matched normal tissue from 14 patients. For patient-level integration, a separate unfiltered matrix comprising 60,609 genes and 14 paired response profiles was generated by calculating log_2_[(tumour TPM + 1)/(normal TPM + 1)] for each gene and patient. The primary PDAC analyses were restricted to 11 matched pairs (22 samples), while the three periampullary pairs were retained for exploratory comparisons. The count-based differential-expression analysis used tximport-derived gene-level counts with effective-length offsets (Section 2.3.3), rather than TPM values or paired response scores.

#### 2.3.3. Differential expression analysis

Differential expression was assessed in 11 PDAC tumour–normal pairs (22 libraries) using DESeq2 [22]. Transcript-level Salmon quantifications were imported with tximport using an Ensembl 108 transcript-to-gene map (ignoreTxVersion = TRUE), and the resulting gene-level counts were modelled with sample-specific effective-length offsets, as recommended for DESeq2. Genes with counts ≥10 in at least 11 libraries were retained (15,360 genes). A paired negative-binomial model (∼ patient + condition) was fitted with normal tissue as the reference, using default library-size normalisation and dispersion shrinkage. Differences were evaluated using Wald tests with Benjamini–Hochberg false discovery rate correction. Genes with absolute log_2_ fold change (FC) ≥1 and adjusted p-value <0.05 were considered differentially expressed; no additional FC shrinkage was applied. As a sensitivity analysis, the model was refitted with rounded gene-level NumReads without a length offset, and the two sets of differentially expressed genes were compared using the Jaccard index and the Spearman correlation of log₂ FCs for shared genes.

For visualisation, patient-level tumour–normal responses were calculated as log_2_[(tumour TPM + 1)/(matched-normal TPM + 1)]. Among genes with TPM >1 in at least five libraries, the 2,000 with the greatest response variance across patients were selected, centred and scaled to unit variance before principal component analysis (PCA). Each patient was represented by one point, reflecting variation in tumour-associated expression changes. These TPM-based responses were not used as DESeq2 inputs.

#### 2.3.4. Pathway enrichment analysis

Over-representation analysis was performed separately for genes upregulated and downregulated in tumours, using the paired DESeq2 results and thresholds of adjusted p-value <0.05 and absolute log_2_ FC ≥1. Following exclusion of unmapped identifiers and removal of duplicate gene symbols, upregulated and downregulated unique symbols were tested separately against Enrichr libraries [23] through GSEApy. The GO_Biological_Process_2023, Reactome_2022 and KEGG_2021_Human libraries were interrogated. Complete direction-specific gene lists were submitted; no restriction to the top five or ten genes was applied. Benjamini–Hochberg-adjusted p-values were obtained separately for each library and direction, and terms with adjusted p-values <0.05 were considered enriched. The genes tested by DESeq2 were used as the background. Complete enrichment results, including overlapping genes, overlap counts, odds ratios and unadjusted and adjusted p-values, were retained. A top five pathway summary was subsequently generated for presentation.

#### 2.3.5. Immune, stromal and tumour-microenvironment inference

Immune and stromal inference was performed on the 11 matched PDAC tumour–normal pairs using Salmon-derived gene-level transcripts per million (TPM), consistent with the RNA-seq quantification workflow used for differential-expression analysis. Ensembl identifiers were mapped to gene symbols, duplicate entries were aggregated by summation, and unmapped identifiers were excluded. Gene-mapping and signature coverage were audited.

Five frameworks were applied: ESTIMATE [24], MCP-counter [25], EPIC [26], xCell [27], and quanTIseq [28]. EPIC and quanTIseq used unlogged TPM, whereas ESTIMATE, MCP-counter and xCell used log_2_ (TPM + 1). quanTIseq was implemented through the native R package quantiseqr, using the TIL10 signature, constrained least-squares deconvolution and mRNA-content scaling. Tumour-associated signature filtering was applied consistently to both conditions. EPIC used the TRef reference for both tumour and adjacent-normal samples. A compatibility adapter enabled xCell’s single sample Gene Set Enrichment Analysis (ssGSEA) step through the supported gene set variation analysis (GSVA) interface while retaining its scoring parameters.

Outputs were interpreted on their native scales: EPIC and quanTIseq estimates as cell fractions, and ESTIMATE, MCP-counter and xCell outputs as method-specific scores. Residual “Other” fractions were not interpreted as measured tumour purity; ESTIMATE’s microarray-calibrated purity estimate was excluded. Matched tumour-normal differences were assessed using two-sided paired Wilcoxon signed-rank tests with a normal approximation to accommodate ties and zeros. Benjamini-Hochberg correction was applied separately within each method.

Paired tumour-normal TME comparisons were assessed using two-sided Wilcoxon signed-rank tests. EPIC analyses were restricted to eight pairs with converged fits in both samples. Nominal and method-wise significance were defined as p <0.05 and Benjamini–Hochberg FDR <0.05, respectively. Tumour-only programme activity was quantified from log_2_(TPM + 1) expression using single-sample gene set enrichment analysis (ssGSEA) with 19 selected MSigDB_Hallmark_2020 sets. GSEApy v1.3.0 was used with rank-based normalisation, weight 0.25, gene-set sizes of 15-500 mapped genes and seed 42. Scores were standardised across the 11 tumours.

Twelve ESTIMATE/MCP-counter features were individually z-scored across tumours and averaged with equal feature weights into nine-feature immune and three-feature stromal composites. The standardised Hallmark epithelial–mesenchymal transition (EMT) score was retained separately. Scores ≥their cohort median were classified as high and those below it as low. Stromal/EMT-high, immune-low status was assigned when stromal and EMT scores were high and immune scores were low. Immune-high, stromal-low status was assigned when immune scores were high and stromal scores were low, irrespective of EMT. Remaining tumours were classified as mixed/intermediate.

### 2.4. Proteomics analysis

#### 2.4.1. Sample preparation

To remove the paraffin wax from the tissues, 300 µl of xylene was added to the tissue in a 1.5 ml Eppendorf tube and shaken for 5 minutes (this was repeated three times). The samples were then centrifuged at 12,000 g for 2 minutes, and the xylene was discarded. After paraffin removal, 300 µl of 100%, 85%, and 70% ethanol washes were added to the tissue samples for rehydration; the samples were shaken for 10 minutes and centrifuged at 12,000 g for 2 minutes (this was repeated twice for each ethanol concentration). The samples were then washed with 50 µl of 0.1% formic acid for 1 minute and centrifuged for 2 minutes at 12,000 g.

Prior to proteomic profiling, four protein extraction workflows were evaluated using eight technical replicates of 60 µm FFPE breast cancer tissue sections (two replicates per method). The methods included barocycler-assisted extraction (BARO60), Pixul with DTT (P_DTT60), Pixul with additional sonication (P_S60), and Pixul-only extraction (PIXUL60), using an adapted protocol based on Mar et al. (2024) [29]. To account for FFPE-associated chemical modifications, mass spectrometry data were processed in Spectronaut with and without the inclusion of DimethNter O, deoxidation, and methylene modifications. Peptide and protein-group identifications were compared between the two search approaches to evaluate the effect of incorporating these modifications (**Table S2**).

For the method optimisation dataset only, median-based global normalisation was applied in Spectronaut to minimise technical variation between runs. Signal intensity distributions before and after normalisation were evaluated using boxplots (**Figure S1**). This normalisation procedure was distinct from the variance-stabilising normalisation subsequently applied to the PDAC cohort for differential protein abundance analysis.

Extraction efficiency and reproducibility were evaluated by comparing peptide and protein-group identifications, intraday coefficients of variation (CVs), protein hydrophobicity, isoelectric point (pI), and molecular weight distributions (**Figures S2-S7**).

Although Pixul with additional sonication yielded the highest number of identified proteins, differences between the extraction methods were not statistically significant. The Pixul-only workflow was therefore selected for its high-throughput efficiency, fewer processing steps, and reduced sample handling.

For the selected workflow, tissue samples were immersed in 75 µl of lysis buffer (100 mM Tris-HCl, 4% SDS, pH 7.5), incubated at 60 °C for 30 minutes, and transferred into Pixul plates. Proteins were extracted using a pulse setting of 50, pulse repetition frequency of 1.0, burst setting of 20, and processing time of 10 minutes. Extracts were subsequently centrifuged at 14,000 × g for 15 minutes, and the supernatants were collected for protein digestion.

#### 2.4.2. Protein digestion

The extracted proteins were incubated with 10 mM dithiothreitol (DTT), to reduce disulfide bonds in proteins formed by oxidation of sulfhydryl groups on cysteine, at 60 °C for 30 min and alkylated (to stabilise free sulfhydryl groups and improve peptide yield) in the dark with 40 mM iodoacetamide (IAA) at room temperature for 30 min. Alkylation was quenched with 10 mM DTT. The extracted proteins were bound to magnetic hydrophilic interaction liquid chromatography (HILIC) beads (ReSyn Biosciences, Pretoria, South Africa) and digested with trypsin (1:20; enzyme: protein) at 47 °C for 2 h. Protein digestion was subsequently performed in a 96-well deep-well plate using the KingFisher™ duo magnetic handling station (Thermo Fisher Scientific). Following digestion, the beads were removed, and the peptide samples were transferred to 2 mL LoBind tubes. The samples were then dried overnight using the CentriVap speed vacuum dryer to remove the buffer by vacuum evaporation while preserving the chemical and biological structure of the peptides.

#### 2.4.3. Evotip loading and data acquisition

Peptide samples (0.5 µg) were loaded onto Evotips according to the manufacturer’s instructions (Evosep Biosystems). Analysis was conducted on the Evosep One LC system (Evosep Biosystems, Denmark) coupled to a timsTOF HT mass spectrometer (Bruker). Peptides were separated on an 8 cm × 150 µm internal-diameter analytical column packed with 1.9 µm C18 particles (Evosep ApS, Odense, Denmark). The column was maintained at 40 °C, and the standard 60-samples-per-day method was used with a 21-min gradient. Data were acquired in data-independent acquisition mode with parallel accumulation–serial fragmentation (dia-PASEF), over a scan range of m/z 100–1700. The trapped ion mobility spectrometry (TIMS) ramp and accumulation times were both set to 100 ms.

#### 2.4.4. Differential abundance analysis

Raw data were processed in Spectronaut V21 with FFPE-associated chemical modifications (DimethNter O, deoxidation, methylene) included in the search. Identifications were filtered at 1% FDR at both precursor and protein-group level. Protein-group abundance was calculated using MaxLFQ from MS2 fragments of proteotypic precursors. Cross-run normalisation was disabled and no imputation was performed.

RStudio Version 2026.8.2.200 and R version 4.4.2 were used for downstream analysis. Runs with fewer than 500 quantified protein groups were excluded, resulting in one patient being removed from downstream analysis (patient 9). Protein groups were tested only if they were quantified in both the tumour and normal samples of at least 6 of 10 paired patients, resulting in 1323 proteins taken for differential abundance analysis. Protein abundance was transformed and normalised using variance-stabilising normalisation (VSN v3.74.0), with no imputation of missing values.

Limma version 3.62.2 was used to identify differentially abundant proteins. The model design was fitted with PatientIDs as a fixed blocking factor to allow for a paired design (∼ 0 + PatientID + Condition). Empirical Bayes (eBayes) moderation was applied to enhance variance estimation, with intensity-dependent variance trend and robust hyperparameter estimation. P-values were adjusted with the Benjamini–Hochberg method across all 1323 tested protein groups. In total, 23 proteins were differentially abundant at FDR < 0.05 and an absolute log_2_ FC > 1. Proteins were ranked based on their log_2_ FC and adjusted p-values (Benjamini–Hochberg FDR correction). For the 11 primary-cohort patients, VSN-transformed protein abundances of matched tumour and normal samples were used for differential analysis and multi-omics integration. Differential abundance analyses were performed separately in the 19-patient proteomics cohort and in the 11 primary-cohort patients.

#### 2.4.5. Pathway enrichment analysis

Pathway analysis of differentially expressed proteins was conducted using Reactome version 82 [30]. A cut-off of 0.05 was used, and p-values were adjusted with the Benjamini-Hochberg correction. Pathway enrichment was performed with Enrichr using the library background.

### 2.5. Multi-omics integration

MOFA+ [31] was used to integrate binary WES mutation calls, tumour–normal RNA log2 responses and log2-transformed tumour protein abundances across 11 PDAC patients. Missing protein observations were retained as missing values, which MOFA+ accommodates natively, and RNA and protein features were standardised across patients. Five latent factors were fitted using Bernoulli likelihoods for mutations and Gaussian likelihoods for RNA and proteins. Patients were clustered using k-means, with cluster number selected by silhouette scores. For sample-exclusion sensitivity analyses (patient 35; patients 9 and 51; all three), the full model, including feature selection and standardisation, was refitted for each scenario, and cluster agreement with the full fit was summarised using the adjusted Rand index. Total-model reconstruction R² was computed over observed cells using all five factors as an in-sample diagnostic.

Factors were annotated by enrichment analysis of the 300 RNA features with the largest absolute loadings. Candidate features were ranked by absolute factor loading within each modality, and the top 200 features per modality were compared across layers. Integrated heatmaps and overlaps between mutated and differentially expressed genes were generated. RNA and protein features were compared between tumours with retained KRAS hotspot calls (n = 5) and those without (n = 6), using two-sided Mann–Whitney tests with Benjamini–Hochberg correction.

### 2.6. Comparison with TCGA PAAD

The African cohort was compared with TCGA-PAAD data (RNA-seq, n = 178; reverse-phase protein array (RPPA), n = 123; Multi-Center Mutation Calling in Multiple Cancers project (MC3) somatic mutation calls, n = 177. Joint PCA was performed on absolute tumour expression on a common log_2_ scale. Per-gene somatic mutation frequencies were compared between the 11 PDAC patients and TCGA PAAD MC3 calls, with Benjamini–Hochberg-adjusted p-values. For pathway-level comparison, recurrently mutated genes (mutated in ≥ 2 samples) in each cohort were tested for enrichment, and FDR-significant terms (adjusted p < 0.05) were compared directly between cohorts. Terms were also assigned to broad categories using ordered, case-insensitive keyword rules; these rules and the underlying terms and adjusted p-values were retained, but category-level summaries were not used as evidence of concordance. Because DIA proteomic and RPPA abundance scales could not be harmonised, no direct protein-level comparison was made. Genetic ancestry classifications for TCGA-PAAD patients, including the AFR and AFR_ADMIX consensus labels derived from five ancestry inference methods, were retrieved directly from the publicly available supplementary dataset [32]. Nine patients had either label; of these, 8 had RNA, 6 had RPPA and 9 had MC3 data, with 5 represented in all three datasets. Because of differences in cohort size, ancestry composition, platforms and data processing, all comparisons with TCGA PAAD were considered exploratory.

## 3. Results

### 3.1. Demographic and clinical characteristics of PDAC patients

The primary multi-omics cohort comprised 11 PDAC patients, all with tumours arising in the head of the pancreas, with a mean age of 56.4 years (range 35-76); nine were female and two were male. Most tumours were moderately differentiated (G2, n = 7) and stage IIB (n = 5); lymphovascular invasion was present in six and perineural invasion in eight patients. The three periampullary patients (median age 45 years, range 38-50; two female) formed the exploratory comparison group. The proteomics cohort comprised 19 paired PDAC patients, all with tumours of the pancreatic head (mean age 56.5 years, range 35-76; 12 female). Tumour/stroma ratio is the pathologist-estimated percentage of tumour versus stromal area on the analysed tumour block; stroma-high was defined as >50% stroma. The available clinical records did not contain the intestinal-versus-pancreatobiliary histological subtype for the ampullary/periampullary cases. **Table 1** presents the clinical characteristics.

**Table 1:** Demographic details and PDAC clinical characteristics of study participants.

| **Variable** | **Category** | **Primary<br>multi-omics cohort<br>(n = 11)** | **Proteomics<br>cohort<br>(n = 19)** |
|---|---|---|---|
| **Age (years)** | Mean (range) | 56.4 [35–76] | 56.5 [35–76] |
| **Sex** | Female | 9 (81.8%) | 12 (63.2%) |
|  | Male | 2 (18.2%) | 7 (36.8%) |
| **Tumour stage** | IIB | 5 | 9 |
|  | IB | 2 | 3 |
|  | IA | 1 | 2 |
|  | IIIB | 1 | 2 |
|  | III | 0 | 0 |
|  | IIIA | 0 | 0 |
|  | IIA | 1 | 1 |
| **Tumour grade** | G2 | 7 | 13 |
|  | G2 to G3 | 2 | 4 |
|  | G3 | 0 | 0 |
|  | G1 | 2 | 2 |
| **Necrosis** | Absent | 8 (72.7%) | 13 (68.4%) |
|  | Present | 3 (27.3%) | 6 (31.6%) |
| **Lymph Vascular Invasion** | Absent | 5 (45.5%) | 7 (36.8%) |
|  | Present | 6 (54.5%) | 12 (63.2%) |
| **Tumour/stroma ratio (% tumour area)** | Median (range) | 70 (40–80) | 60 (30–80) |
|  | Stroma-high (>50% stroma) | 3 (27.3%) | 9 (47.4%) |

### 3.2. Genomics analysis

The WES layer was evaluated to determine the cohort’s genetic background prior to multi-omics integration. After filtering, the 11-patient PDAC cohort contained 6,496 candidate somatic variants across 4,319 genes. Mutation burden was uneven: patient 35 was a marked outlier, contributing 4,873 of the 6,496 filtered records (75.0%), compared with 361 in the next-highest patient, and its median tumour VAF was 0.461, compared with 0.0805 in the other patients (Figure 1A). Strict tumour filtering alone did not explain this outlier, and a WES-wide sensitivity analysis excluding patient 35 was not performed. In a per-allele audit, 6,496 of 6,497 alternate alleles met the filtering criteria; the failing allele belonged to a multiallelic *CCDC136* record whose passing allele had 8 of 133 alternate reads (∼6%) in the matched normal, so this call requires review rather than assertion of somatic status. These variants met the stated computational filters; their inclusion does not establish biological validity or recurrent cohort-wide driver status. Substantial inter-patient genomic variability was seen in the recurrent mutation landscape, with most mutations occurring sporadically across several regions and only a small number of genes recurrently mutated across patients (**Figure 1B**). Genes that are often mutated may have biological significance, especially those related to extracellular matrix interactions, cell adhesion, migration, and tumour–stroma communication. These findings nominate recurrently altered genes for further evaluation.

**Figure 1:**
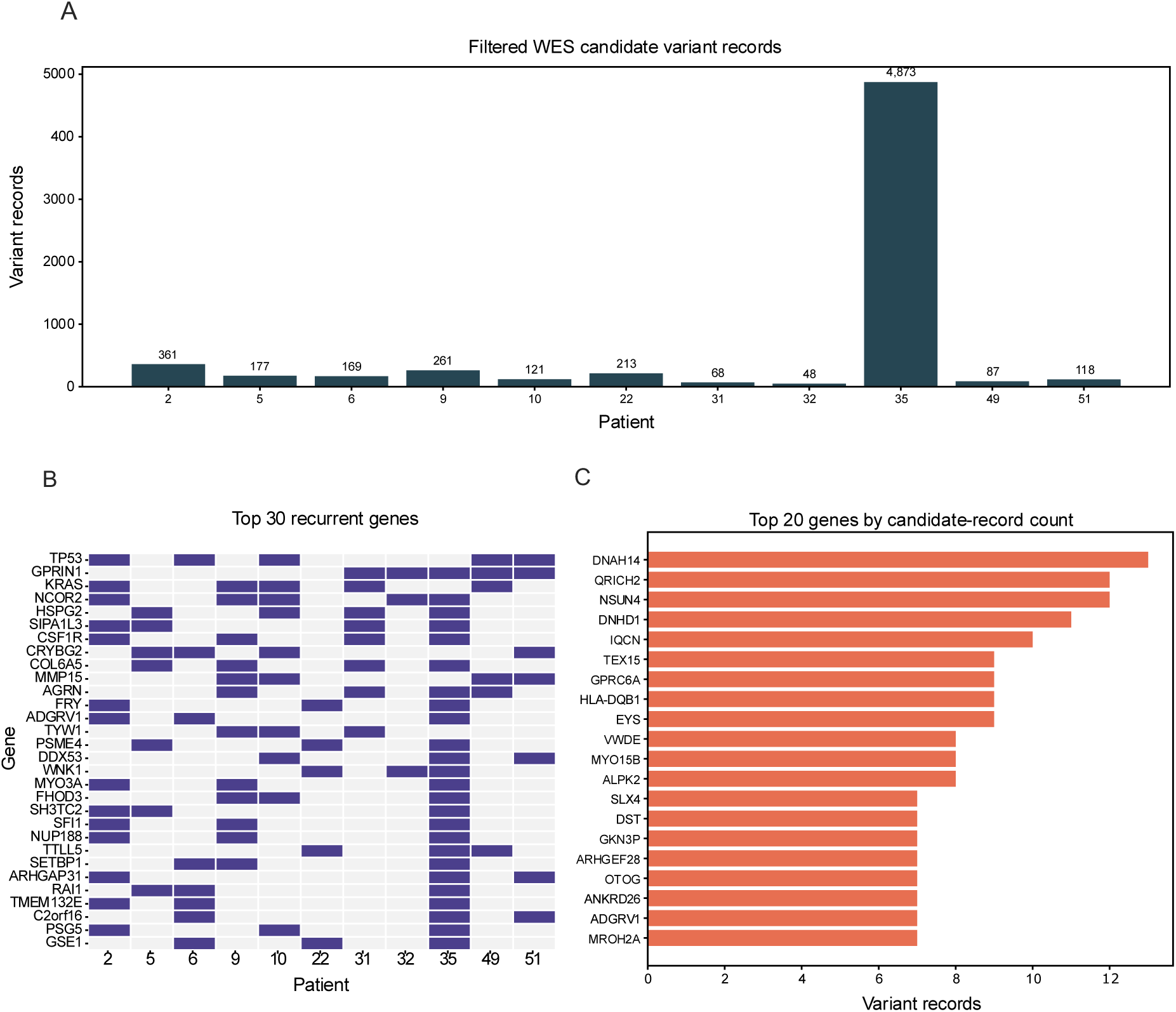
Somatic mutation landscape of the 11-patient PDAC cohort. (A) Filtered WES candidate variant records per patient; patient 35 is a marked outlier (4,873 of 6,496 records). (B) Oncoprint of recurrently mutated genes across the 11 PDAC patients, showing shared and patient-specific genomic alterations. Each row represents a gene, each column represents a patient, and coloured cells indicate mutation presence. The figure highlights genes that are altered across multiple patients as well as genes that appear in more patient-specific patterns. (C) Top 20 genes by candidate-record count identified by WES. The bar plot shows the 20 genes with the most variants in the PDAC cohort. Gene names are shown on the y-axis, and the x-axis shows the total number of variants found for each gene. *DNAH14* had the greatest number of variants (13), followed by *NSUN4* and *QRICH2* (12 each) and *DNHD1* (11).

Canonical *KRAS* hotspot mutations were identified in five of the 11 PDAC tumours (patients 2, 9, 10, 31 and 49), comprising four codon 12 substitutions (G12V, G12D and two G12R) and one codon 61 substitution (Q61L), with tumour VAFs of 5.1–18.1% (Table 2). All four assessed *KRAS* hotspot loci had ≥20× depth in all 14 tumour–normal pairs; this is a site-specific check and does not establish callability across the full gene or hotspot region. The remaining six PDAC tumours are therefore described as having no detected *KRAS* hotspot variant. *TP53*, *GPRIN1*, *KRAS* and *NCOR2* were the most frequently mutated genes, each altered in five of the 11 patients (**Figure 1B**). Ranking genes by total variant count gave a complementary view: *DNAH14* (13 variants), *NSUN4* and *QRICH2* (12 each), *DNHD1* (11) and *IQCN* (10) carried the most variants (**Figure 1C**), reflecting allelic diversity within one or a few patients rather than recurrence across individuals.

**Table 2:** *KRAS* hotspot variants identified by WES in the PDAC cohort.

| **Patient** | **Genomic variant** | **Protein change** | **Depth** | **Allele depth (ref, alt)** | **VAF** |
|---|---|---|---|---|---|
| 2 | chr12:25245350 C>A | p.G12V | 133 | 121, 12 | 9.0% |
| 9 | chr12:25227342 T>A | p.Q61L | 127 | 104, 23 | 18.1% |
| 10 | chr12:25245351 C>G | p.G12R | 198 | 180, 18 | 9.1% |
| 31 | chr12:25245350 C>T | p.G12D | 275 | 261, 14 | 5.1% |
| 49 | chr12:25245351 C>G | p.G12R | 346 | 313, 32 | 9.2% |

MSI profiling with MSIsensor-pro classified nine of the 11 PDAC tumours, including all five *KRAS*-mutant tumours, as microsatellite stable (MSI score < 5%). Patients 35 (15.22%) and 51 (6.81%) fell within the MSI-intermediate range (**Table S3**). Patient 35 also carried moderate-impact missense variants in *MSH2* (VAF 47.9%) and *PMS2*, and moderate-impact *MSH6* variants were observed in patients 9 and 10. However, intermediate MSI scores and moderate-impact MMR-gene variants do not by themselves establish mismatch-repair deficiency, and these cases require orthogonal validation by an MSI assay or MMR immunohistochemistry.

### 3.3. Transcriptomics analysis

Length-aware paired DESeq2 analysis of the 11 PDAC patients tested 15,360 expressed genes and identified 563 genes at FDR < 0.05, of which 485 also had an absolute log₂ FC ≥ 1 (380 upregulated and 105 downregulated) (Figure 2A). In a sensitivity analysis using rounded Salmon NumReads without a length offset, 405 genes met both thresholds; the two analyses shared 302 genes (Jaccard index = 0.514), and log₂ FCs for shared genes were highly correlated (Spearman ρ = 0.969). These differentially expressed genes were visualised in a volcano plot according to their log_2_ FC and –log_10_ adjusted p-value. To assess variation in transcriptomic responses across patients, PCA was performed on the tumour-normal RNA response profiles. This analysis showed marked inter-patient heterogeneity, with PC1 and PC2 explaining 44.2% and 15.7% of the variance, respectively, and patient 51 separating along PC1 (**Figure 2B**).

**Figure 2:**
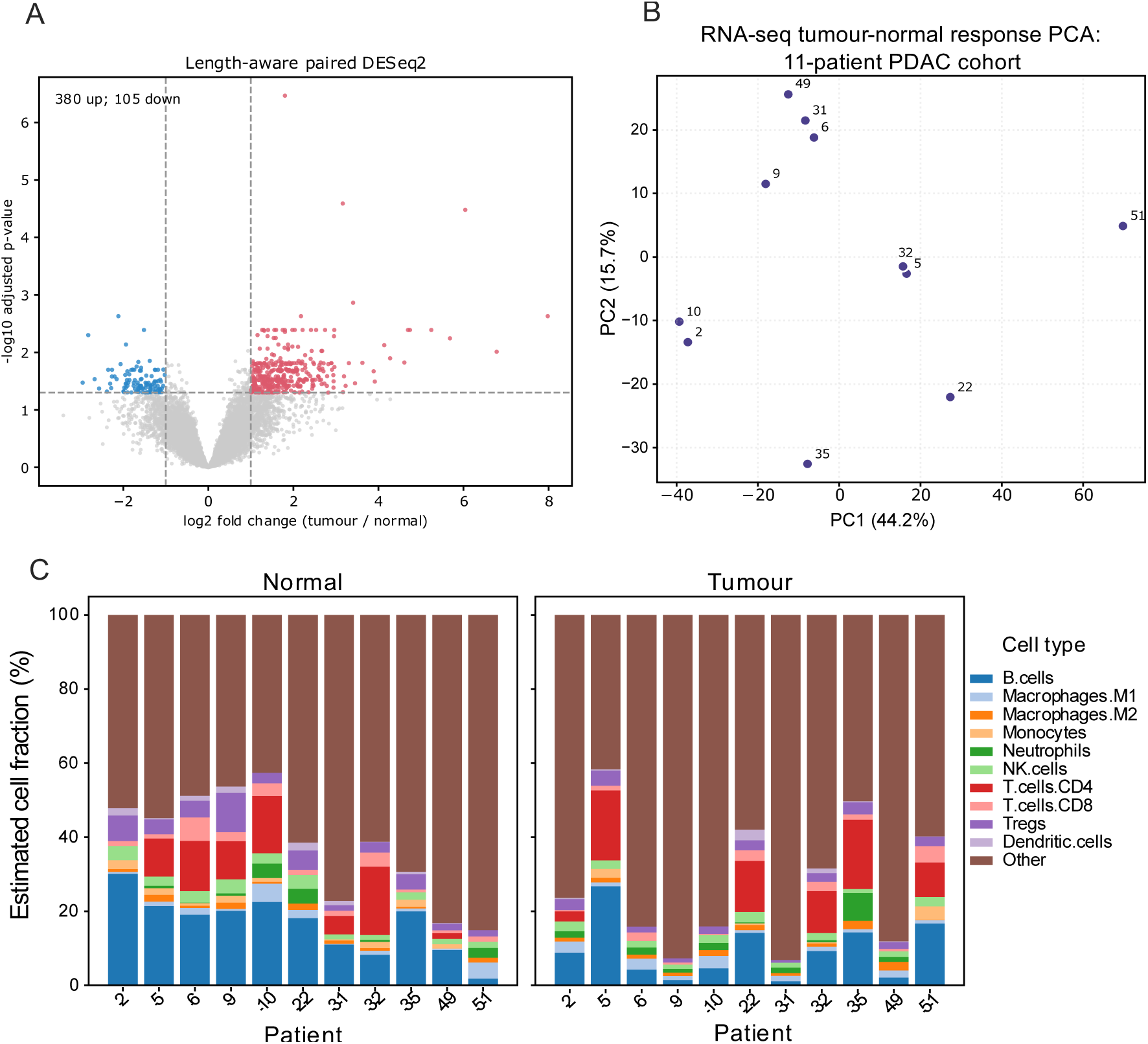
Transcriptomic and tumour-microenvironment profiles of the 11-patient PDAC cohort. (A) Volcano plot showing dysregulated genes between PDAC and normal adjacent tissues. Red and blue markers represent 380 upregulated and 105 downregulated genes, respectively (length-aware paired DESeq2 with tximport effective-length offsets; FDR < 0.05, |log₂ FC| ≥ 1). Genes are plotted according to their FC and –log_10_ adjusted p-value. (B) PCA of the 11 tumour–normal RNA response profiles (2,000 most variable features). (C) quanTIseq-estimated immune-cell composition of the 11 paired PDAC samples (normal, left; tumour, right), derived from Salmon gene-level TPM; the residual “Other” fraction is shown but was not interpreted as tumour purity.

To determine the biological processes represented by the differential-expression profile, pathway enrichment analysis was performed separately for upregulated and downregulated genes. Genes upregulated in tumours were strongly enriched for extracellular matrix (ECM) organisation (46 genes; FDR = 1.2×10^−27^), ECM-receptor interaction, focal adhesion and regulation of IGF transport and uptake by IGFBPs. These pathways included fibrillar collagens (*COL1A1*, *COL1A2*, *COL3A1*, *COL5A1*), *FN1*, *SPARC*, *VCAN*, *THBS2*, *MMP2* and *MMP14* (**Table 3**). No pathway reached FDR < 0.05 among the downregulated genes.

**Table 3:** Top five pathways enriched among genes upregulated in PDAC tumours relative to matched normal tissue (paired DESeq2, FDR < 0.05 and |log_2_ FC| ≥ 1; Enrichr).

| **Pathway** | **Genes (n)** | **Genes** | **p-value** | **FDR** |
|---|---|---|---|---|
| Extracellular matrix organization (Reactome R-HSA-1474244) | 46 | *ITGB1*, *COLGALT2*, *SPARC*, *COL16A1*, *CD151*, *ITGB5*, *LAMA2*, *COL14A1*, *ITGB4*, *HTRA1*, *NTN4*, *LRP4*, *FBLN1*, *LAMC2*, *LAMC1*, *FBLN2*, *LTBP1*, *NID2*, *FBLN5*, *EFEMP2*, *EFEMP1*, *CTSK*, *DAG1*, *TIMP2*, *LAMB3*, *ITGA3*, *LUM*, *MMP2*, *FN1*, *BGN*, *HSPG2*, *DCN*, *COL1A1*, *MFAP5*, *MMP14*, *COL3A1*, *VCAN*, *COL1A2*, *COL5A1*, *MMP15*, *COL5A2*, *COL6A1*, *COL8A1*, *ADAM9*, *AGRN*, *FBN1* | 1.65×10<sup>−30</sup> | 1.21×10<sup>−27</sup> |
| ECM–receptor interaction (KEGG) | 21 | *ITGB1*, *ITGB5*, *LAMA2*, *LAMB3*, *ITGB4*, *ITGA3*, *LAMB2*, *FN1*, *LAMC2*, *LAMC1*, *NPNT*, *THBS2*, *HSPG2*, *THBS4*, *COL1A1*, *COL1A2*, *FRAS1*, *COL6A1*, *DAG1*, *SPP1*, *AGRN* | 2.39×10<sup>−18</sup> | 5.07×10<sup>−16</sup> |
| Extracellular matrix organization (GO:0030198) | 27 | *APP*, *COLGALT2*, *COL16A1*, *COL14A1*, *ELN*, *LAMC1*, *NID2*, *CREB3L1*, *CTSK*, *SH3PXD2B*, *QSOX1*, *HMCN1*, *POSTN*, *GSN*, *LUM*, *MMP2*, *NPNT*, *COL1A1*, *MMP14*, *COL3A1*, *CCDC80*, *COL1A2*, *SPINT1*, *COL5A1*, *MMP15*, *COL5A2*, *COL8A1* | 6.05×10<sup>−18</sup> | 1.21×10<sup>−14</sup> |
| Focal adhesion (KEGG) | 25 | *ITGB1*, *ITGB5*, *LAMA2*, *ITGB4*, *LAMC2*, *LAMC1*, *THBS2*, *EGFR*, *THBS4*, *CCND1*, *PDGFD*, *PDGFC*, *ERBB2*, *SPP1*, *FLNC*, *JUN*, *LAMB3*, *ITGA3*, *LAMB2*, *FN1*, *PARVA*, *COL1A1*, *COL1A2*, *COL6A1*, *MYL9* | 1.61×10<sup>−14</sup> | 1.70×10<sup>−12</sup> |
| Regulation of IGF transport and uptake by IGFBPs (Reactome R-HSA-381426) | 20 | *APP*, *SERPINA1*, *IGFBP5*, *KLK1*, *GOLM1*, *IGFBP3*, *MMP2*, *IGFBP2*, *FN1*, *LAMC1*, *LTBP1*, *CHRDL1*, *FSTL1*, *CST3*, *VCAN*, *GPC3*, *SPARCL1*, *IGFBP7*, *QSOX1*, *FBN1* | 4.14×10<sup>−14</sup> | 1.53×10<sup>−11</sup> |

#### Immune and stromal microenvironment

Immune and stromal composition was estimated with five deconvolution frameworks in the 11 matched PDAC tumour–normal pairs (eight pairs for EPIC; **Figure S8**). Tumours showed nominally higher ESTIMATE stromal and MCP-counter fibroblast scores and nominally lower lymphoid-associated signals, including xCell CD4^+^ T-cell, CD4^+^ central memory T-cell, naive CD8^+^ T-cell and pro-B-cell scores and quanTIseq regulatory T-cell fractions (paired Wilcoxon p < 0.05). In quanTIseq, the mean estimated B-cell fraction was 16.6% in normal tissue and 9.4% in tumours (median paired difference −7.4 percentage points; p = 0.068), and the mean regulatory T-cell fraction was 4.2% and 2.3%, respectively (p = 0.045) (**Table S4**; **Figure 2C**). However, no immune or stromal feature remained significant after Benjamini–Hochberg correction within its method. The tumour–normal immune differences therefore represent heterogeneous, method-dependent trends rather than a statistically established cohort-wide shift in immune-cell proportions.

Hallmark programme scoring with ssGSEA showed continuous variation in EMT, hypoxia, TGF-β signalling, KRAS signalling, proliferation (E2F targets, G2-M checkpoint and MYC targets), metabolic and interferon/inflammatory programmes rather than a single dominant tumour state (**Figure 3A**). Patient 35 had the highest proliferation and inflammatory/complement scores, whereas patient 51 had the lowest EMT, TGF-β signalling, angiogenesis and hypoxia scores. Using cohort-median thresholds, four tumours were classified as stromal/EMT-high and immune-low (patients 2, 10, 31 and 49), four as immune-high and stromal-low (patients 5, 32, 35 and 51) and three as mixed/intermediate (patients 6, 9 and 22) (**Figure 3B, C**). These groups are descriptive and cohort-relative rather than externally validated subtypes.

**Figure 3:**
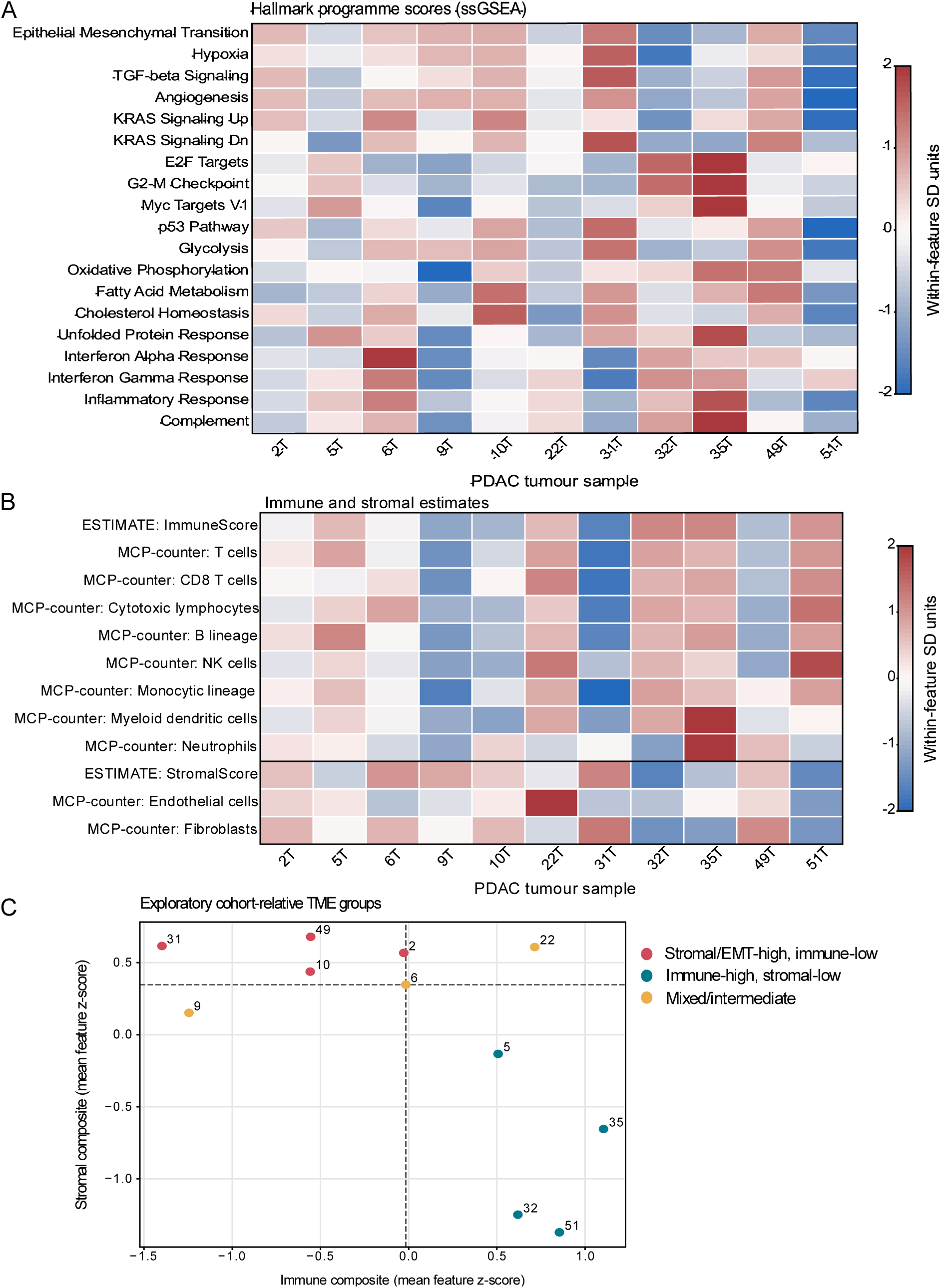
Tumour programme and microenvironment profiles of the 11 PDAC tumours: (A) ssGSEA scores of 19 selected Hallmark programmes; (B) ESTIMATE and MCP-counter immune and stromal estimates, row-standardised for display; (C) exploratory cohort-relative TME groups based on immune and stromal composite scores (mean feature z-scores), with dashed lines indicating cohort medians.

### 3.4. Proteomics analysis

This study aimed to refine a protein extraction protocol for FFPE tissue samples and implement it to explore the proteomic profile of South African PDAC patients. Optimization was performed using eight replicates of 60 µm FFPE breast cancer tissue samples (two replicates per method). The finalized method was then applied to 38 PDAC tissue samples, comprising 19 paired tumour and adjacent normal samples, for protein analysis. Because the differences between methods were small, the Pixul-only workflow was selected for its high-throughput efficiency and minimal handling steps; the full method comparison is presented in the Supplementary Results (**Tables S2**; **Figures S1–S7**). Differential abundance analyses were then performed in the 19-patient proteomics cohort and in the 11 primary-cohort patients.

In the 19-patient proteomics cohort, 97 proteins were dysregulated in tumours (51 upregulated and 46 downregulated; **Figure S9**). Among upregulated proteins, Reactome pathway enrichment analysis identified six significantly enriched pathways (FDR-adjusted p-value < 0.05), predominantly associated with extracellular matrix organisation, elastic fibre formation and collagen biosynthesis. These included extracellular matrix organisation (FDR = 8.84 × 10⁻⁶), elastic fibre formation (FDR = 7.87 × 10⁻⁶) and collagen formation (FDR = 0.041). Among downregulated proteins, 15 pathways were significantly enriched after FDR correction. These were primarily associated with platelet activation and aggregation, immune system processes, phagocytosis, RHO GTPase signalling and haemostasis. Significant pathways included platelet activation, signalling and aggregation (FDR = 0.0159), the adaptive immune system (FDR = 0.0159) and the immune system (FDR = 0.0216). (**Tables S5** and **S6**).

In the 11 primary-cohort patients, 23 proteins were dysregulated (15 upregulated and 8 downregulated; **Figure 4**). 6 pathways among upregulated proteins and 6 among downregulated proteins had nominal p-values below 0.05. However, none remained significant following Benjamini–Hochberg correction for multiple testing (FDR-adjusted p-value < 0.05). The nominally enriched pathways included elastic fibre formation and extracellular matrix organisation among upregulated proteins, and platelet activation and haemostasis among downregulated proteins. These findings should therefore be interpreted as exploratory trends rather than statistically significant pathway enrichment. (**Tables S7** and **S8**).

**Figure 4:**
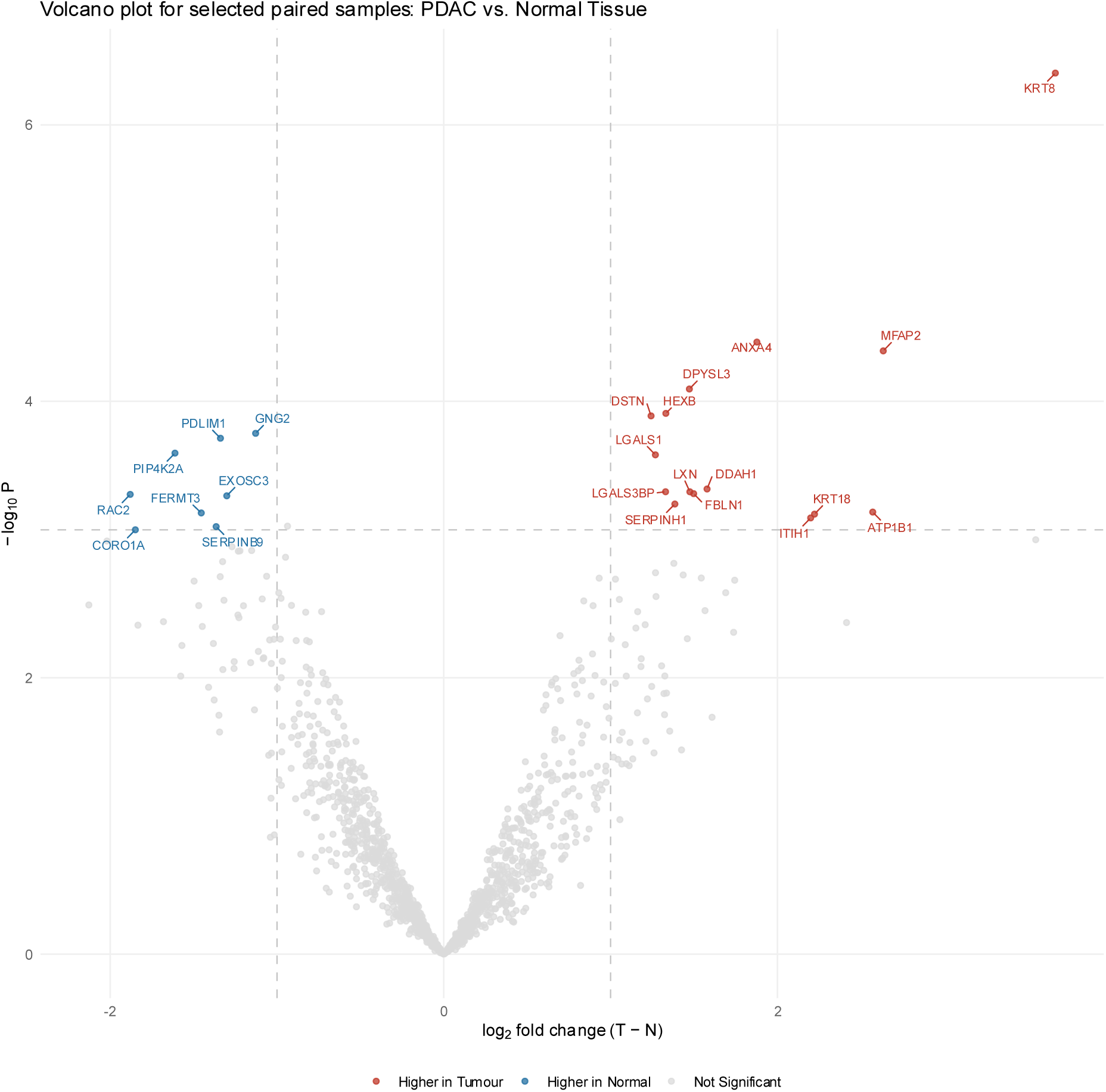
Proteomic differences between PDAC and normal adjacent tissues. Volcano plot showing dysregulated proteins between PDAC and normal adjacent tissues in the 11 primary-cohort patients. Blue and red markers represent 8 downregulated and 15 upregulated proteins, respectively. Proteins are plotted according to their log₂ FC and −log₁₀ unadjusted p-value; proteins highlighted as differentially abundant were selected using Benjamini–Hochberg-adjusted p < 0.05 and |log₂ FC| > 1.

### 3.5. Multi-omics integration and comparison with TCGA PAAD

#### 3.5.1. Multi-omics factor analysis

Comparison of the somatically mutated genes with the paired DESeq2 differentially expressed genes showed limited overlap: 133 genes were both mutated and differentially expressed, whereas 332 were differentially expressed without a somatic mutation and 4,186 were mutated without significant expression change (**Figure 5A**). Genomic alteration and transcriptomic dysregulation therefore captured different sets of features, although assay coverage and gene mapping also affect the overlap.

**Figure 5:**
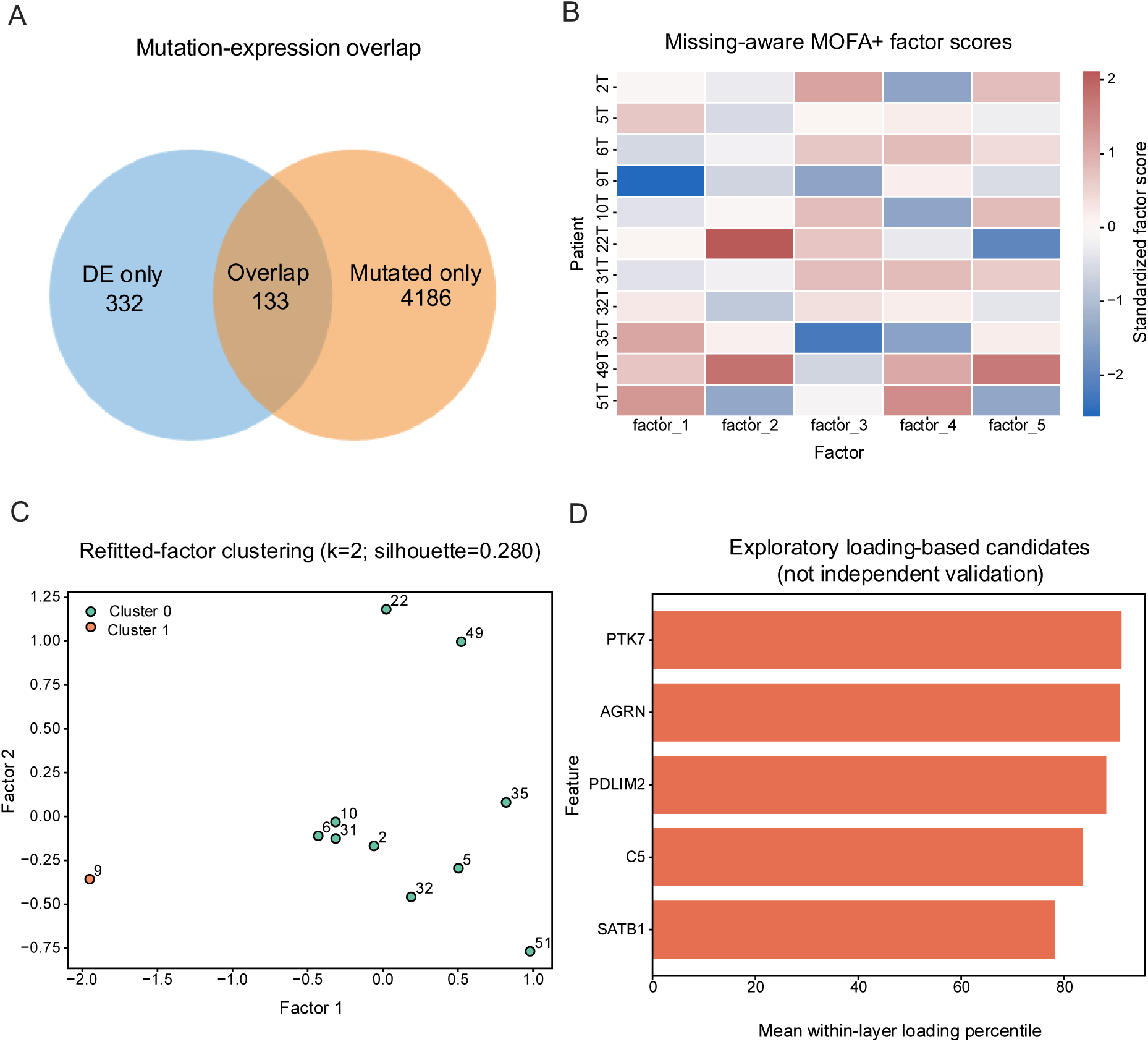
Exploratory multi-omics factor analysis (MOFA+) of the 11-patient PDAC cohort. (A) Overlap between somatically mutated genes and paired DESeq2 differentially expressed genes. (B) Missing-aware MOFA+ patient factor heatmap (standardised factor scores); rows represent patients and columns the five latent factors, with colour indicating relative factor activity. (C) Exploratory k-means clustering (k = 2, silhouette = 0.280) of patients projected on refitted MOFA Factors 1 and 2. (D) Loading-based candidate features shared by two layers, shown by mean within-layer loading percentile; cross-layer support is not independent validation.

Missing-aware MOFA+ integrated filtered WES, tumour–normal RNA log2 response and log2 proteomic abundance for the 11 PDAC patients into five latent factors (**Figure 5B**). Rather than reflecting a single dominant axis, the factor structure indicated that molecular heterogeneity in this cohort is distributed across several partially distinct programmes: individual tumours showed different combinations of factor activity, with patient 9 scoring strongly negative on Factor 1, patients 22 and 49 scoring highest on Factor 2 and patient 35 scoring lowest on Factor 3. Using all five factors, observed-cell total-model reconstruction R² was 24.8% for WES, 70.7% for RNA and 30.3% for proteomics. These are in-sample diagnostics, not held-out validation (**Figure S10**).

K-means clustering of the refitted factor scores identified two exploratory clusters (silhouette score = 0.280), with patient 9 separated from the remaining ten patients along Factor 1 (Figure 5C). When the full model was refitted for each exclusion scenario, cluster assignments matched the full fit after excluding patient 35 (adjusted Rand index = 1.00) but not after excluding patients 9 and 51 or all three patients (adjusted Rand index = 0.00 for both) (Figure S11). The clusters are therefore sensitive to sample exclusion and should not be interpreted as robust molecular subgroups.

Candidate features were ranked by absolute loading within each modality, and the top 200 features per modality were compared across layers. Five features were shared by two layers, namely *PTK7*, *AGRN*, *PDLIM2* and *C5* by WES and proteomics and *SATB1* by WES and RNA, and none was shared by all three layers (Figure 5D; Figure S12). The previously reported three-layer support for *TLN1* and *SEC24C* was not reproduced in this ranking. Cross-layer representation reflects feature-space overlap and is not independent validation of any candidate. An exploratory comparison of tumours with (n = 5) and without (n = 6) a detected *KRAS* hotspot variant across RNA response and proteomic features was also performed but is hypothesis-generating only, because both groups were small. Recurrent driver mutations and high-variance RNA and protein features are summarised for each patient in **Figure S13**.

#### 3.5.2. Comparison with TCGA PAAD

To assess whether the molecular signals observed in this small cohort reflect general pancreatic cancer biology, the African dataset was compared with TCGA-PAAD, a large, well-characterised cohort dominated by patients of European ancestry (RNA n = 178; RPPA n = 123; MC3 n = 177). Several technical differences constrain this comparison: the cohorts differ greatly in size, so a single mutated patient represents a much larger frequency increment in the African cohort than in TCGA; RNA quantification pipelines differ; African proteomics used DIA mass spectrometry, whereas TCGA used antibody-based RPPA; and only approximately 21 proteins could be matched between the two protein platforms. The comparison was therefore structured from sample-level and feature-level comparisons towards pathway-level overlap, with each comparison subject to these technical limitations.

In a joint PCA of absolute tumour expression on a common log_2_ scale, the 11 African PDAC samples separated from TCGA PAAD along PC1 (49.9% of variance), which cannot distinguish biological differences from differences in tissue preservation, library processing and quantification (**Figure 6A**). Within the African cohort, tumours formed two groups along PC2, one of which contained all five *KRAS*-mutant tumours. Because of the technical separation, this analysis is exploratory and shows that uncorrected sample-level comparison is not an appropriate validation strategy.

**Figure 6:**
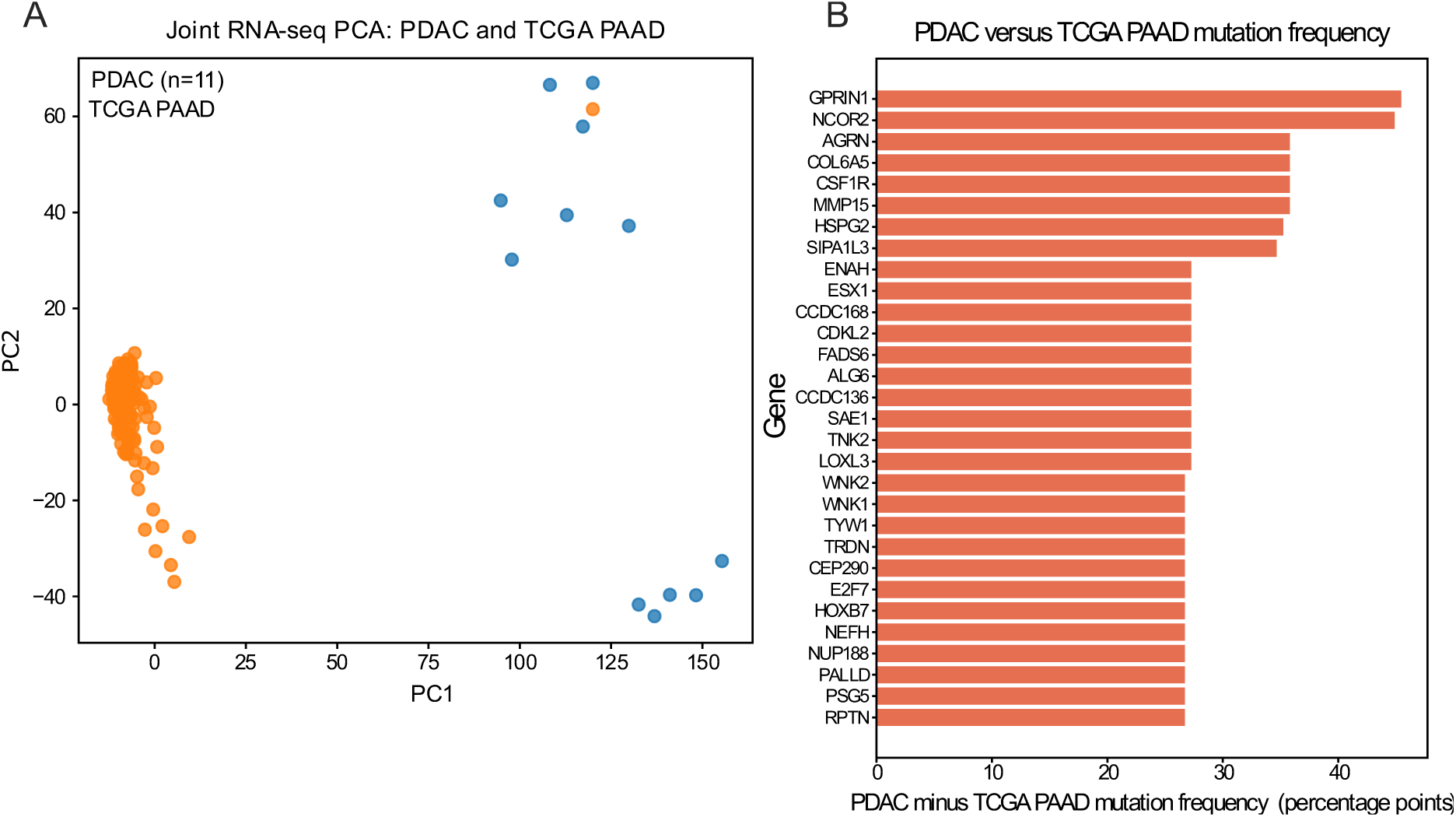
Exploratory comparison of the African PDAC cohort with TCGA PAAD. (A) Joint PCA of absolute tumour expression on a common log2 scale for the 11 African PDAC tumours and TCGA PAAD (exploratory). (B) Genes with the largest positive mutation-frequency differences between the African cohort and TCGA PAAD (percentage points).

Per-gene mutation frequencies were compared between the African cohort and TCGA PAAD (**Figure 6B**). *KRAS* (45.5% vs 66.7%), *TP53* (45.5% vs 61.0%) and *SMAD4* (9.1% vs 20.9%) were mutated less frequently in the African cohort, although none of these differences was statistically significant. The largest positive differences involved genes rarely or never mutated in TCGA PAAD, such as *GPRIN1* (5/11 vs 0/177) and *ENAH*, *LOXL3*, *ALG6* and *TNK2* (3/11 each). Because a single mutated patient represents 9.1% of the African cohort and FFPE-related artefacts cannot be excluded, these genes are candidates for validation rather than evidence of ancestry-specific recurrence. No direct protein-level comparison was made because the DIA and RPPA abundance scales could not be harmonised.

Pathway enrichment of recurrently mutated genes (mutated in ≥ 2 samples) was then compared between cohorts. Restricting the comparison to FDR-significant terms, six unique terms were significant in the African cohort and 310 in TCGA PAAD, and five were shared exactly: ECM–receptor interaction, Extracellular Matrix Organization, Assembly of Collagen Fibrils and Other Multimeric Structures, Collagen Formation, and Laminin Interactions. A broad-theme summary considered previously included nonsignificant terms and depended on predefined categories, and it is therefore not presented as evidence of concordance.

An ancestry-restricted TCGA reference based on genetic ancestry labels (AFR or AFR_ADMIX) was also evaluated, but this subset was very small (RNA n = 8, RPPA n = 6, MC3 n = 9), and only five patients had all three data layers, compared with 111 in the full TCGA PAAD cohort (**Figures S14** and **S15**). Direct African-versus-TCGA feature-level comparisons are therefore statistically fragile, and cross-cohort findings are interpreted at the pathway level.

### 3.6. Exploratory comparison with periampullary tumours

The three periampullary tumours (patients 11, 17 and 23) were compared descriptively with the 11 PDAC tumours using WES, matched RNA tumour–normal and matched proteomic data. *KRAS* hotspot variants were detected in five PDAC patients, and no *KRAS* hotspot variant was detected in the three periampullary patients (Figure 7A). Patient 23, a poorly differentiated (G3) ampullary tumour, had the highest MSI score in the series (23.79%) and carried a stop-gained *MSH2* variant (VAF 17.6%), identifying it as a candidate with no detected KRAS hotspot variant, an elevated computational MSI score and a predicted truncating MSH2 variant; patients 11 and 17 were microsatellite stable (**Table S3**).

**Figure 7:**
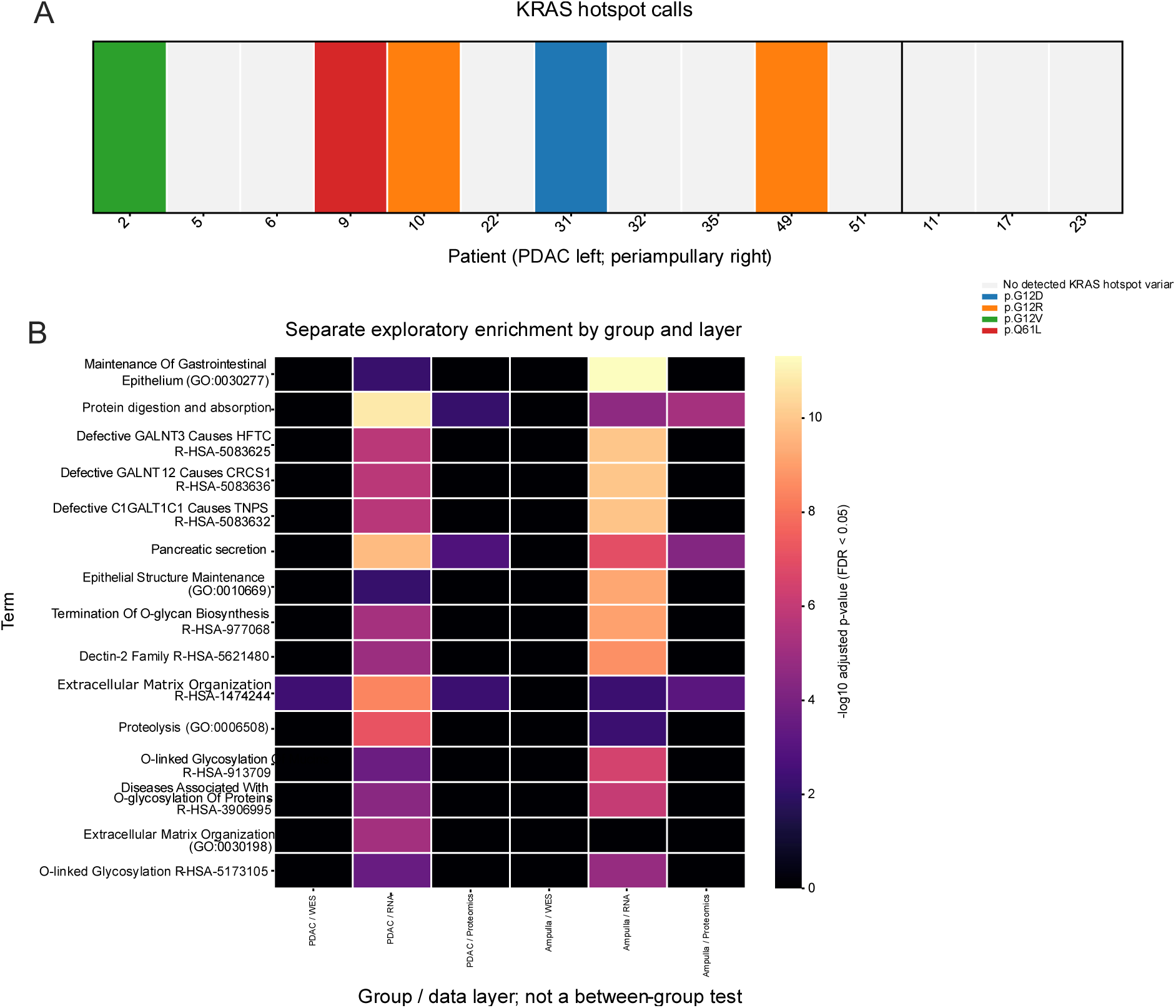
Exploratory comparison of PDAC (n = 11) and periampullary (n = 3) tumours. (A) Patient-level *KRAS* hotspot calls; grey indicates no detected *KRAS* hotspot variant. (B) Separate exploratory enrichment of WES, RNA-response and proteomic features by group and data layer, shown as −log₁₀ adjusted p-value (FDR < 0.05); the display does not test differences between groups.

Pathway enrichment of WES, RNA-response and proteomic features was performed separately for each group and data layer (Figure 7B). In the periampullary RNA responses, the most strongly enriched terms were mucin– and epithelium-related, including maintenance of gastrointestinal epithelium (*MUC2*, *TFF1*, *TFF2*, *TFF3*, *MUC13*, *SOX9*, *MUC4*, *MUC6*; FDR = 4.8×10⁻¹²) and O-linked glycosylation of mucins, whereas PDAC RNA responses were most strongly enriched for protein digestion and absorption, pancreatic secretion and ECM organisation; several terms were enriched in both groups. Because the periampullary group contains only three cases, these comparisons are descriptive and hypothesis-generating, and no formal patient-level test of differences between groups was performed. Because the intestinal-versus-pancreatobiliary subtype was not recorded, the mucin-related terms cannot establish a histological subtype.

## 4. Discussion

This study provides an integrated genomic, transcriptomic and proteomic characterisation of PDAC in South African patients using archival FFPE tissue. Despite marked patient-specific genetic variation, ECM organisation, cell–matrix interaction and focal adhesion signals recurred across the bulk transcriptomic and proteomic data. However, platelet and immune response-associated proteins were found to be reduced.

*KRAS* hotspot mutations were detected in 5 of 11 PDAC tumours (45%), lower than the frequencies above 90% reported in large, predominantly European-ancestry series [33] and the 67% observed in the TCGA PAAD calls analysed here. This may partly reflect FFPE-related DNA damage, variable tumour cellularity and stringent variant filtering, because the observed *KRAS* allele fractions were low (5.1–18.1%). The six tumours without detected hotspot variants cannot yet be classified as biologically KRAS-wild-type because low tumour allele fractions and the calling threshold may limit sensitivity. Mutation burden was dominated by a single outlier (patient 35), which also had an MSI-intermediate score and moderate-impact *MSH2* and *PMS2* variants. Together with the MSI-high, *MSH2*-truncated periampullary tumour, these findings nominate candidates for mismatch-repair testing, which is clinically relevant because MMR-deficient pancreatic cancers can respond to immune checkpoint blockade [34].

The enrichment of extracellular matrix (ECM)-related biology was one of the most consistent findings across the transcriptome and proteomic datasets, in keeping with stromal remodelling in this South African PDAC cohort. Because these are bulk-tissue measurements, they do not establish whether the ECM-associated changes arise from tumour cells, fibroblasts or other stromal cells. Pathologist estimates provide context: the median tumour area was 70% (range 40–80%) in the primary cohort, with 3 of 11 tumours classified as stroma-high, and 60% (range 30–80%) in the proteomics cohort, with 9 of 19 stroma-high; these estimates do not identify the cellular source of individual molecules. At the transcriptomic level, the 380 genes upregulated in tumours were dominated by ECM organisation, ECM–receptor interaction and focal adhesion, including fibrillar collagens, *FN1*, *SPARC*, *MMP2* and *MMP14*, and *VCAN* and *THBS2* were upregulated at both the RNA and protein levels. These results are in line with a previous proteomic study by Nweke et al. (2020), which used SWATH-MS to analyse matched tumour and adjacent normal pancreatic tissues from South African patients and found a significant enrichment of proteins involved in cell-ECM interactions, ECM organization, and related intracellular signalling pathways [16]. More recently, Buthelezi et al. (2026) used Mag-Net-based proteomic characterization of extracellular vesicle-enriched plasma from PDAC patients in South Africa to describe comparable results. According to their research, PDAC patients had considerably higher levels of VCAN and THBS2 than healthy controls, indicating enrichment of ECM remodelling and epithelial-mesenchymal transition pathways [35]. This desmoplastic programme is consistent with the activated-stroma subtypes defined by transcriptomic classification of PDAC [36,37] and nominates stromal ECM proteins such as VCAN and THBS2 as candidates for future tissue or circulating biomarker studies; diagnostic performance, treatment prediction and clinical utility were not assessed in this study.

At the protein level, ECM organisation was one of the most significantly enriched pathways among upregulated proteins, consistent with known roles of desmoplasia and matrix remodelling in PDAC progression [12,38].

The decreased levels of immunological and platelet-associated proteins may not always signify that the pathways are irrelevant in PDAC. Rather than a total loss of pathway activity, the observed downregulation may reflect changes in cellular composition, tissue compartmentalization, or post-translational regulation [39,40]. The RNA-based deconvolution analyses were directionally consistent with the proteomic data, showing nominally lower T-cell, B-cell and regulatory T-cell signals and higher cancer-associated fibroblast signals in tumours. However, none of these differences survived method-wise multiple-testing correction, and the five frameworks do not report interchangeable cell proportions. The immune microenvironment in this cohort is therefore better described as continuous and heterogeneous, with stromal-high/immune-low tumours (patients 2, 10, 31 and 49) and immune-high/stromal-low tumours (patients 5, 32, 35 and 51) at the extremes of a spectrum.

Although exploratory, integration with MOFA+ supported a multi-axis view of this heterogeneity. Only 133 genes were both mutated and differentially expressed, indicating that the genomic and transcriptomic layers captured largely different features. In the missing-aware MOFA+ refit, no loading-ranked candidate was shared by all three layers, and the exploratory patient clusters changed when patients 9 and 51 were excluded; the factors and clusters therefore describe heterogeneity within this cohort rather than reproducible molecular subgroups. An exploratory comparison with TCGA PAAD showed that, although individual mutated genes and sample-level expression profiles differed, five FDR-significant pathway terms derived from recurrently mutated genes were shared, all related to ECM, collagen and laminin biology. Combined with the ECM-associated expression and proteomic profiles, this provides descriptive context for established PDAC processes, whereas gene-level differences, such as the lower *KRAS* frequency and genes such as *GPRIN1* that were frequently mutated here but not in TCGA, require validation.

The exploratory comparison with periampullary tumours should be interpreted cautiously. No *KRAS* hotspot variant was detected in any of the three tumours, their RNA responses included mucin-related terms (*MUC2*, *TFF1*–*3*, *MUC13*, *SOX9*), and one had an MSI score above the exploratory high threshold with a predicted truncating *MSH2* variant. With only three cases, no formal between-group test and no recorded intestinal-versus-pancreatobiliary subtype, these mucin-related findings are hypothesis-generating and cannot establish a histological subtype or a unique molecular pathway. They nonetheless support analysing periampullary tumours separately from PDAC in larger future studies.

Limitations of this study include the reliance on FFPE samples, which may introduce biases related to protein degradation and chemical modifications. Including FFPE-associated modification parameters increased the reported identification counts, although this observation does not establish that fixation-related biases were removed [43,44]. The primary multi-omics cohort comprised only 11 patients, and the periampullary group comprised three. MOFA factors, patient clusters, candidate rankings and group comparisons are therefore exploratory. The immune estimates and MSI calls were computational, and no tissue was available for orthogonal MSI or MMR testing. Comparisons with TCGA PAAD were limited by differences in platforms and processing and by the very small number of African-ancestry patients in TCGA. Validation of the candidate biomarkers in larger, prospective and ancestry-diverse cohorts is required. Filtered variant counts require a validated callable coding denominator before they can be interpreted as clinical tumour mutational burden. MOFA+ reconstruction diagnostics were in-sample rather than held-out, and patient clusters changed when patients 9 and 51 were excluded, which constrains biological interpretation of the factors and clusters. The *KRAS* depth check was site-specific and did not establish callability across the full gene or hotspot region, and no WES-wide sensitivity analysis excluding the patient 35 outlier was performed. Finally, the ECM-associated RNA and protein findings are bulk-tissue signals and do not establish tumour-cell-specific expression; potential biomarkers remain candidates for future study, with no diagnostic performance, treatment prediction or clinical utility established.

Overall, this study demonstrates that integrated multi-omics profiling of archival FFPE tissue is feasible in South African patients with PDAC, providing a basis for extending molecular research on PDAC in other under-represented populations. As Africa is projected to face a significant increase in pancreatic cancer burden by 2040 [3,5], investment in region-specific molecular profiling will be critical to address global health disparities.

## 5. Conclusion

We integrated genomic, transcriptomic and proteomic profiles from archival FFPE tissues to characterise pancreatic-head PDAC in South African patients. Extracellular matrix-associated changes emerged as the clearest shared tumour–normal signal in the bulk transcriptomic and proteomic data, alongside substantial interpatient molecular heterogeneity. Immune estimates varied across tumours, without statistically supported cohort-wide differences after multiple-testing correction. Mucin-related expression terms in the three periampullary tumours are hypothesis-generating but support analysing these malignancies separately from PDAC in larger cohorts. This study broadens the representation of African patients in PDAC molecular research and provides a foundation for investigating genomic variation alongside tumour-microenvironment programmes. Larger African cohorts and independent validation will be needed to determine whether the candidate proteins and expression patterns identified here can contribute to biomarker development or patient stratification.

## 6. Declarations

### 6.1. Ethics

Ethical clearance was obtained from the Human Research Ethics Committee (HREC) of the University of the Witwatersrand (M240755).

### 6.2. Consent for publication

Not applicable

### 6.3. Competing interests

The authors declare that they have no competing interests.

### 6.4. Funding

EEN was supported by the University of the Witwatersrand’s Friedel Sellschop Award and by the National Research Foundation (NRF) through its Research Development Grants for Y-Rated Researchers programme (grant no. CSRP240407212642). SC and the research project were supported by the NRF through its Support for Rated and Unrated Researchers grant (grant no. SRUG210504598998).

### 6.5. Data availability

The mass spectrometry proteomics data have been deposited in the ProteomeXchange Consortium via the PRIDE [1] partner repository with the dataset identifier PXD086491. RNA sequencing data and Whole-exome sequencing data are available upon reasonable request. Processed data and analysis code are available from the corresponding author on reasonable request.

### 6.6. Author contributions

EEN conceptualized the study. EEN, SC and SB provided funding for the study. SD, SN, NN, PM, NE, PN, JC, DO, MN, TM, JD, JOJ, LFZ, SP, SB, SC, and EEN contributed to investigation, data acquisition, analysis, and/or interpretation of the findings. EEN and SC supervised the study. SD, NN, EEN drafted the manuscript, and all authors contributed to manuscript revision, critically reviewed the manuscript for important intellectual content, and approved the final version for submission.

## 6.7. Acknowledgments

The authors would like to acknowledge DIPLOMICS, a research infrastructure initiative of the Department of Science and Innovation of South Africa.

## Supplementary

**Table S1:**
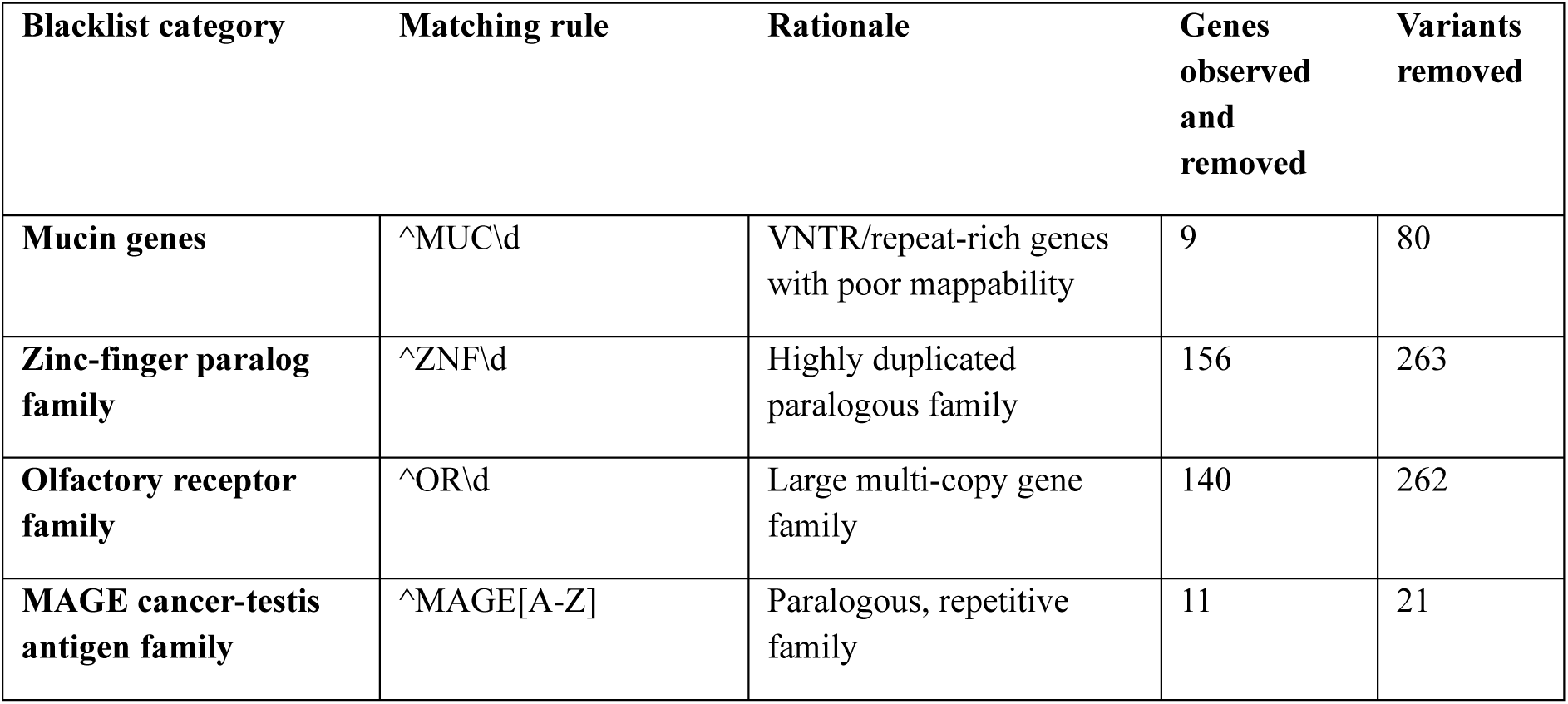
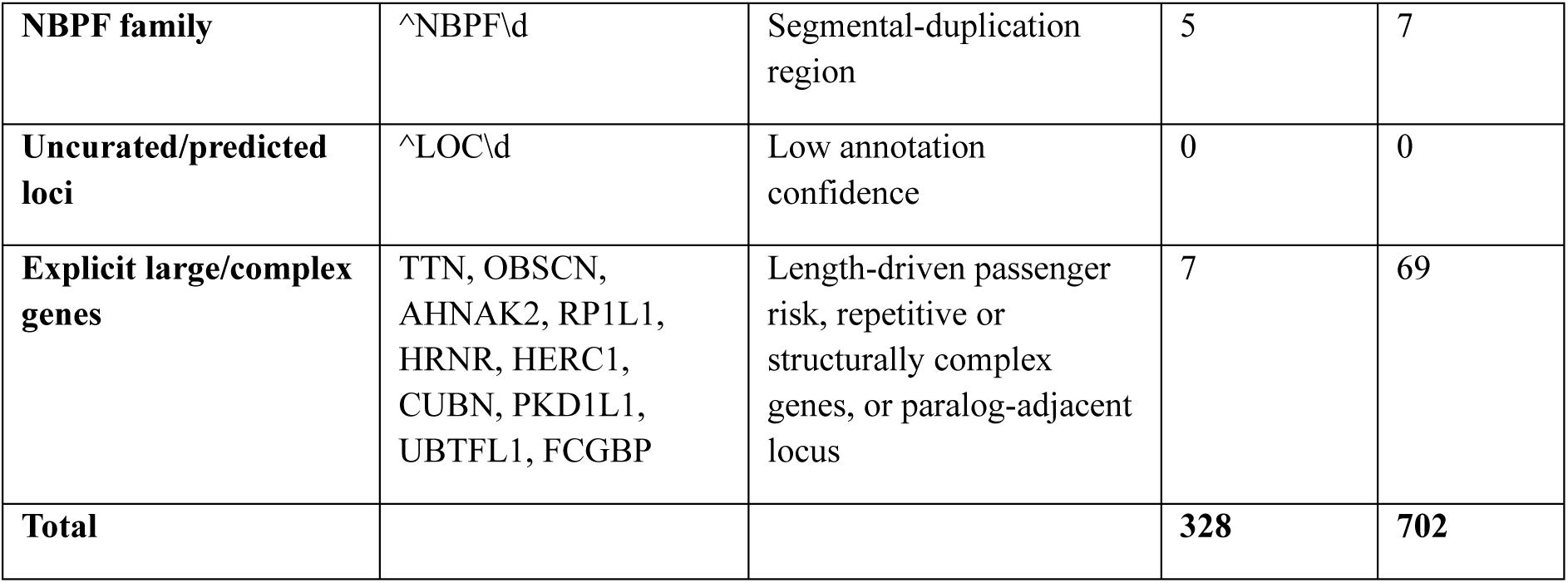
Gene-level exclusion list applied as a conservative sensitivity filter to DeepSomatic somatic variant calls. Genes matching each rule were removed after variant-level filtering; removal does not imply that each excluded variant was an artefact.

| **Blacklist category** | **Matching rule** | **Rationale** | **Genes observed and removed** | **Variants removed** |
|---|---|---|---|---|
| **Mucin genes** | ^MUC\d | VNTR/repeat-rich genes with poor mappability | 9 | 80 |
| **Zinc-finger paralog family** | ^ZNF\d | Highly duplicated paralogous family | 156 | 263 |
| **Olfactory receptor family** | ^OR\d | Large multi-copy gene family | 140 | 262 |
| **MAGE cancer-testis antigen family** | ^MAGE[A-Z] | Paralogous, repetitive family | 11 | 21 |
| **NBPF family** | ^NBPF\d | Segmental-duplication region | 5 | 7 |
| **Uncurated/predicted loci** | ^LOC\d | Low annotation confidence | 0 | 0 |
| **Explicit large/complex genes** | TTN, OBSCN, AHNAK2, RP1L1, HRNR, HERC1, CUBN, PKD1L1, UBTFL1, FCGBP | Length-driven passenger risk, repetitive or structurally complex genes, or paralog-adjacent locus | 7 | 69 |
| **Total** |  |  | **328** | **702** |

**Table S2:** Overview of parameters for data analysed with no modifications and modifications.

| No modifications |  | Modifications |  |
| Parameter | Identification | Parameter | Identification |
|---|---|---|---|
| Ave peptides | 17 924 | Ave peptides | 18 535 |
| Ave protein groups | 2 610 | Ave protein groups | 2 933 |
| Ave proteins | 2 742 | Ave proteins | 3 047 |

**Table S3:** Microsatellite instability scores (MSIsensor-pro) across the 14 sequenced patients. Scores below 5% were treated as MSS, 5–<20% as MSI-intermediate and ≥20% as MSI-high (exploratory thresholds).

| **Patient** | **Group** | **Informative sites** | **Unstable sites** | **MSI score** | **Category** |
|---|---|---|---|---|---|
| 23 | Periampullary | 19,530 | 4,646 | 23.79% | MSI-high |
| 35 | PDAC | 26,316 | 4,004 | 15.22% | MSI-intermediate |
| 51 | PDAC | 12,895 | 878 | 6.81% | MSI-intermediate |
| Remaining 11 patients | 9 PDAC, 2 periampullary | 13,402–35,669 | 103–376 | 0.42–2.15% | MSS |

**Table S4:** quanTIseq-estimated immune-cell fractions in the 11 paired PDAC tumour and adjacent normal samples. Paired p-values are from two-sided Wilcoxon signed-rank tests; FDR, Benjamini–Hochberg correction within quanTIseq.

| **Cell type** | **Normal mean (%)** | **Tumour mean (%)** | **Median paired difference (percentage points)** | **Paired p-value** | **BH FDR** |
|---|---|---|---|---|---|
| B cells | 16.55 | 9.41 | −7.43 | 0.068 | 0.251 |
| Macrophages M1 | 1.63 | 1.70 | +0.11 | 0.756 | 0.907 |
| Macrophages M2 | 0.95 | 1.23 | +0.18 | 0.625 | 0.859 |
| Monocytes | 1.18 | 0.62 | −1.04 | 0.142 | 0.392 |
| Neutrophils | 1.13 | 1.59 | +0.39 | 0.824 | 0.907 |
| NK cells | 2.51 | 1.93 | −0.69 | 0.068 | 0.251 |
| CD4 T cells | 6.78 | 6.79 | −1.52 | 1.000 | 1.000 |
| CD8 T cells | 2.20 | 1.52 | −0.98 | 0.351 | 0.551 |
| Regulatory T cells | 4.18 | 2.31 | −0.78 | 0.045 | 0.251 |
| Dendritic cells | 0.88 | 0.47 | −0.09 | 0.221 | 0.422 |
| Other (residual) | 62.01 | 72.42 | +7.20 | 0.230 | 0.422 |

**Table S5:** Reactome enrichment of upregulated proteins in the 19-patient cohort. *All six pathways passed the FDR threshold (adjusted p-value < 0.05)*.

| **Reactome pathway** | **Gene ratio** | **p-value** | **Adjusted p-value (FDR)** | **Count** | **Genes contributing** |
|---|---|---|---|---|---|
| Elastic fibre formation | 7/37 | 1.99e-07 | 7.87e-06 | 7 | EFEMP1/EFEMP2/EMILIN1/FBLN1/FBN1/LTBP2/MFAP2 |
| Molecules associated with elastic fibres | 7/37 | 1.99e-07 | 7.87e-06 | 7 | EFEMP1/EFEMP2/EMILIN1/FBLN1/FBN1/LTBP2/MFAP2 |
| Extracellular matrix organization | 13/37 | 3.36e-07 | 8.84e-06 | 13 | BGN/COL6A1/COL6A2/COL6A3/EFEMP1/EFEMP2/EMILIN1/FBLN1/FBN1/LTBP2/MFAP2/SER-PINH1/VCAN |
| ECM proteoglycans | 5/37 | 0.000657 | 0.013 | 5 | BGN/COL6A1/COL6A2/COL6A3/VCAN |
| Collagen biosynthesis and modifying en-zymes | 4/37 | 0.00188 | 0.0298 | 4 | COL6A1/COL6A2/COL6A3/SERPINH1 |
| Collagen formation | 4/37 | 0.00311 | 0.0409 | 4 | COL6A1/COL6A2/COL6A3/SERPINH1 |

**Table S6:** Reactome enrichment of downregulated proteins in the 19-patient cohort. *The ten pathways shown are the ten most significant FDR-significant pathways (adjusted p-value < 0.05)*.

| **Reactome pathway** | **Gene ratio** | **p-value** | **Adjusted p-value (FDR)** | **Count** | **Genes contrib-uting** |
|---|---|---|---|---|---|
| Platelet activation, signalling and aggrega-tion | 10/35 | 8.29e-05 | 0.0159 | 10 | CSK/FERMT3/GNAI2/GRB2/PFN1/PLCG2/PRKCB/PTPN6/RAC2/TMSB4X |
| RHO GTPase Effectors | 9/35 | 0.000156 | 0.0159 | 9 | ARPC4/ARPC5/GRB2/H4C1/PFN1/PRKCB/RAC2/WAS/WIPF1 |
| Fcgamma receptor (FCGR) dependent phagocytosis | 6/35 | 0.000257 | 0.0159 | 6 | ARPC4/ARPC5/GRB2/PLCG2/WAS/WIPF1 |
| RHO GTPases Activate WASPs and WAVEs | 5/35 | 0.000387 | 0.0159 | 5 | ARPC4/ARPC5/GRB2/WAS/WIPF1 |
| Parasite infection | 5/35 | 0.000642 | 0.0159 | 5 | ARPC4/ARPC5/GRB2/WAS/WIPF1 |
| Leishmania phagocytosis | 5/35 | 0.000642 | 0.0159 | 5 | ARPC4/ARPC5/GRB2/WAS/WIPF1 |
| FCGR3A-mediated phagocytosis | 5/35 | 0.000642 | 0.0159 | 5 | ARPC4/ARPC5/GRB2/WAS/WIPF1 |
| Leishmania infection | 7/35 | 0.000668 | 0.0159 | 7 | ARPC4/ARPC5/GNAI2/GRB2/PLCG2/WAS/WIPF1 |
| Parasitic Infection Pathways | 7/35 | 0.000668 | 0.0159 | 7 | ARPC4/ARPC5/GNAI2/GRB2/PLCG2/WAS/WIPF1 |
| Adaptive Immune System | 13/35 | 0.000698 | 0.0159 | 13 | CSK/GRB2/H4C1/HLA-A/HLA-DQB1/ICAM3/PLCG2/PRKCB/PSMB10/PTPN6/PTPRC/SIGLEC1/WAS |

**Table S7:** Top Reactome pathways for upregulated proteins in the 11-patient cohort. *Top ten pathways ranked by adjusted p-value; none passed the FDR threshold (adjusted p-value < 0.05)*.

| **Reactome pathway** | **Gene ratio** | **p-value** | **Adjusted p-value (FDR)** | **Count** | **Genes contributing** |
|---|---|---|---|---|---|
| Developmental Lineages of the Mammary Gland | 2/11 | 0.00406 | 0.0658 | 2 | KRT18/KRT8 |
| Developmental Cell Lineages of the Integ-umentary System | 2/11 | 0.00589 | 0.0658 | 2 | KRT18/KRT8 |
| Elastic fibre formation | 2/11 | 0.00692 | 0.0658 | 2 | FBLN1/MFAP2 |
| Molecules associated with elastic fibres | 2/11 | 0.00692 | 0.0658 | 2 | FBLN1/MFAP2 |
| Developmental Cell Lineages | 2/11 | 0.0212 | 0.161 | 2 | KRT18/KRT8 |
| Extracellular matrix organization | 3/11 | 0.0307 | 0.194 | 3 | FBLN1/MFAP2/SER-PINH1 |
| Glycosaminoglycan metabolism | 1/11 | 0.134 | 0.521 | 1 | HEXB |
| Collagen biosynthesis and modifying en-zymes | 1/11 | 0.143 | 0.521 | 1 | SERPINH1 |
| Diseases of glycosylation | 1/11 | 0.152 | 0.521 | 1 | HEXB |
| Ion channel transport | 1/11 | 0.152 | 0.521 | 1 | ATP1B1 |

**Table S8:** Top Reactome pathways for downregulated proteins in the 11-patient cohort. *Top ten pathways ranked by adjusted p-value; none passed the FDR threshold (adjusted p-value < 0.05)*.

| **Reactome pathway** | **Gene ratio** | **p-value** | **Adjusted p-value (FDR)** | **Count** | **Genes contributing** |
|---|---|---|---|---|---|
| Platelet activation, signaling and aggregation | 3/6 | 0.00366 | 0.232 | 3 | FERMT3/GNG2/RAC2 |
| Hemostasis | 3/6 | 0.0129 | 0.232 | 3 | FERMT3/GNG2/RAC2 |
| PIP3 activates AKT signaling | 2/6 | 0.0219 | 0.232 | 2 | PIP4K2A/RAC2 |
| Beta-catenin independent WNT signaling | 2/6 | 0.0219 | 0.232 | 2 | GNG2/RAC2 |
| Intracellular signaling by second messengers | 2/6 | 0.0259 | 0.232 | 2 | PIP4K2A/RAC2 |
| Signaling by WNT | 2/6 | 0.0312 | 0.232 | 2 | GNG2/RAC2 |
| GPVI-mediated activation cascade | 1/6 | 0.0544 | 0.232 | 1 | RAC2 |
| ROS and RNS production in phagocytes | 1/6 | 0.0544 | 0.232 | 1 | RAC2 |
| Phospholipid metabolism | 1/6 | 0.0544 | 0.232 | 1 | PIP4K2A |
| Signal amplification | 1/6 | 0.0544 | 0.232 | 1 | GNG2 |

**Figure S1:**
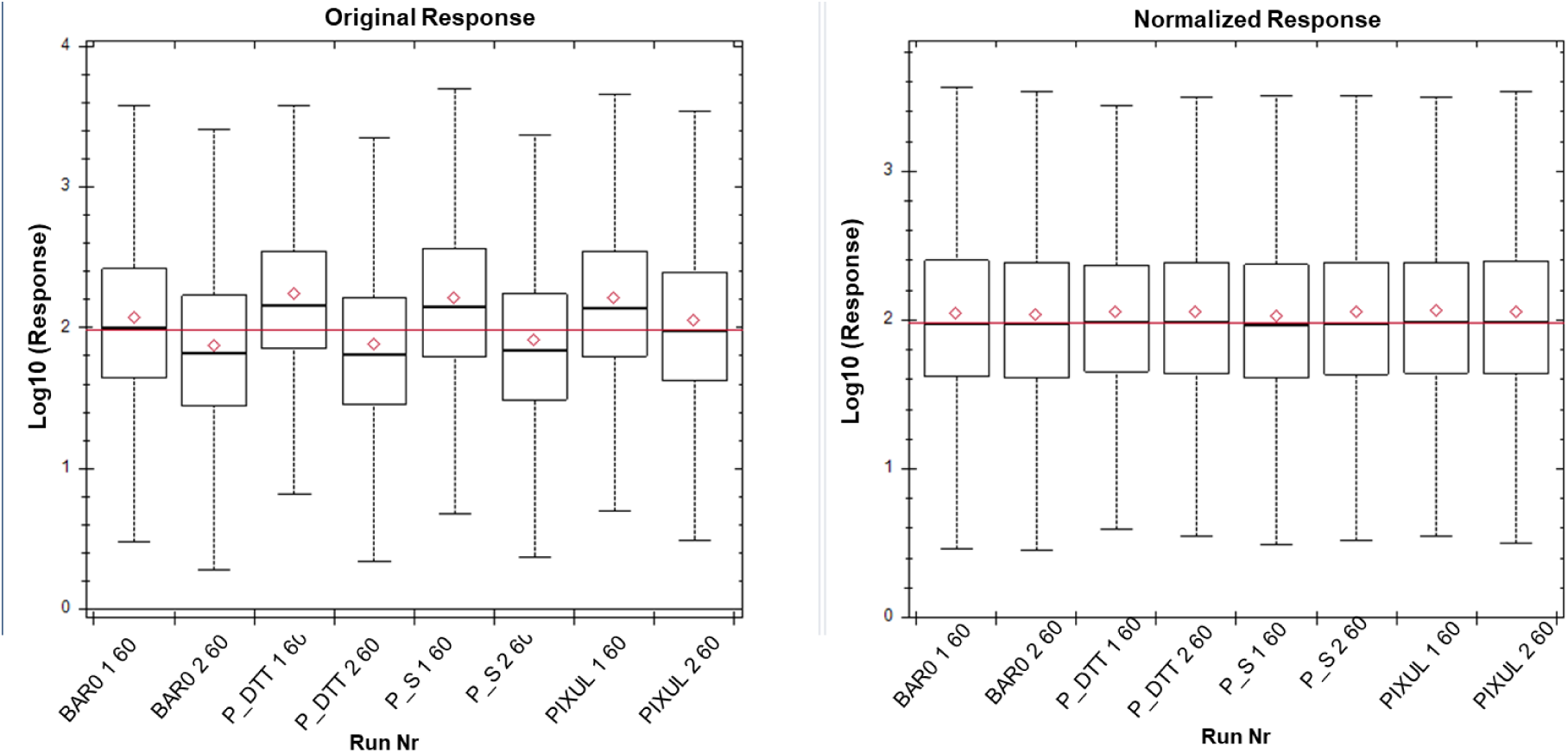
Normalization plot. Box plots displaying the unnormalized signal response of all precursor responses across runs (left) and the corresponding normalized precursor responses for each run (right). Each method included two technical replicates.

**Figure S2:**
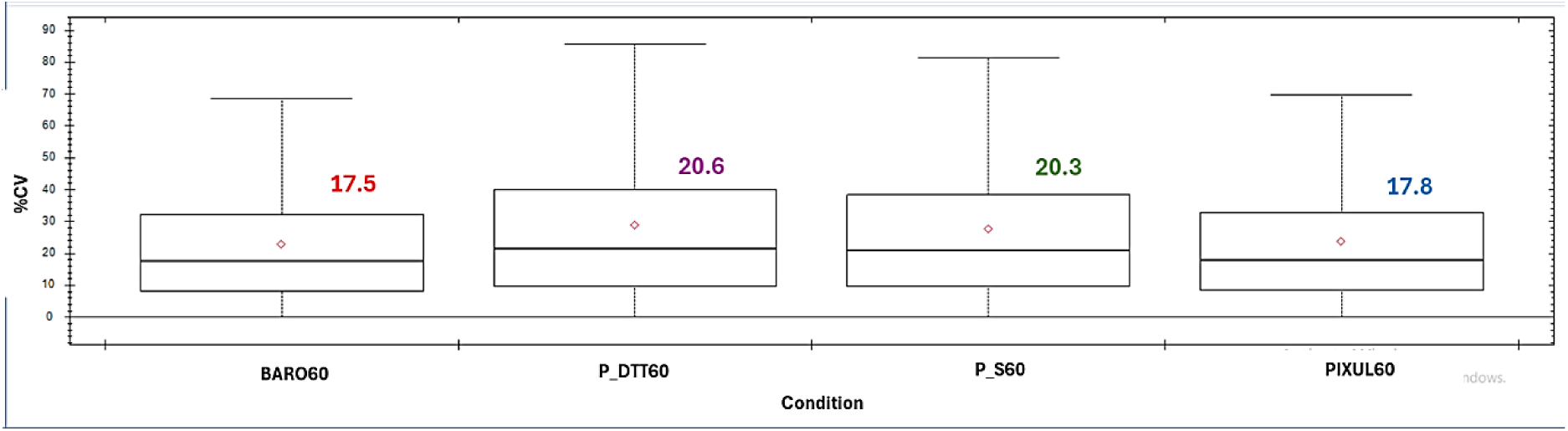
A box plot illustrating variability across all replicates for each condition. The plot represents the median % CV for each FFPE tissue protein extraction method. The %CV of all methods ranged from 17.5% to 20.6%. BARO60: barocycler, P_DTT60: pixul with DTT, P_S60: pixul with sonication, PIXUL60: pixul only.

**Figure S3:**
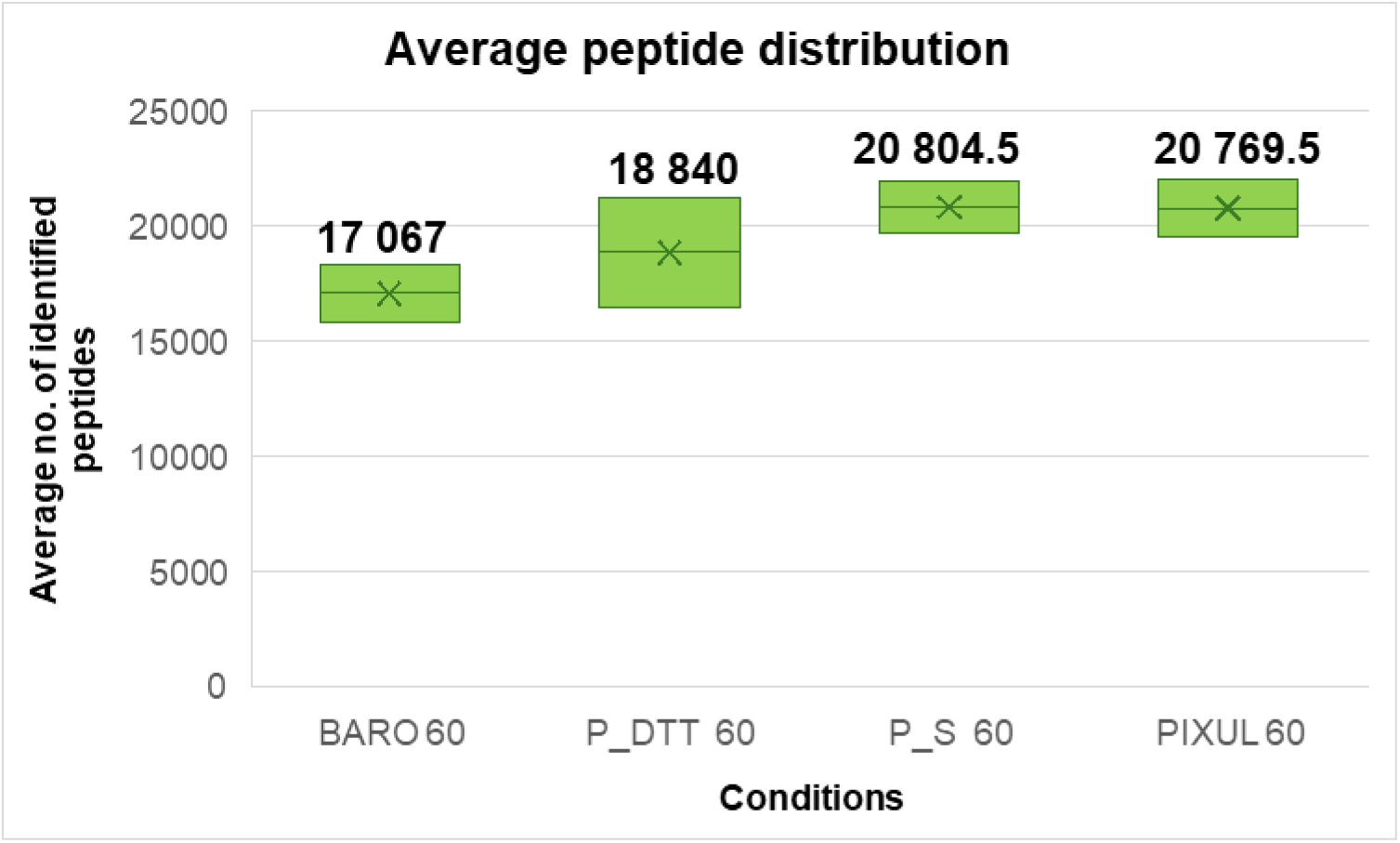
Box and whisker plot of the average peptides identified. Graph shows the average number of identified peptides, under the following conditions: Baro 60 (barocycler), P_DTT 60 (pixul with DTT), P_S 60 (pixul with sonication), PIXUL 60 (pixul only).

**Figure S4:**
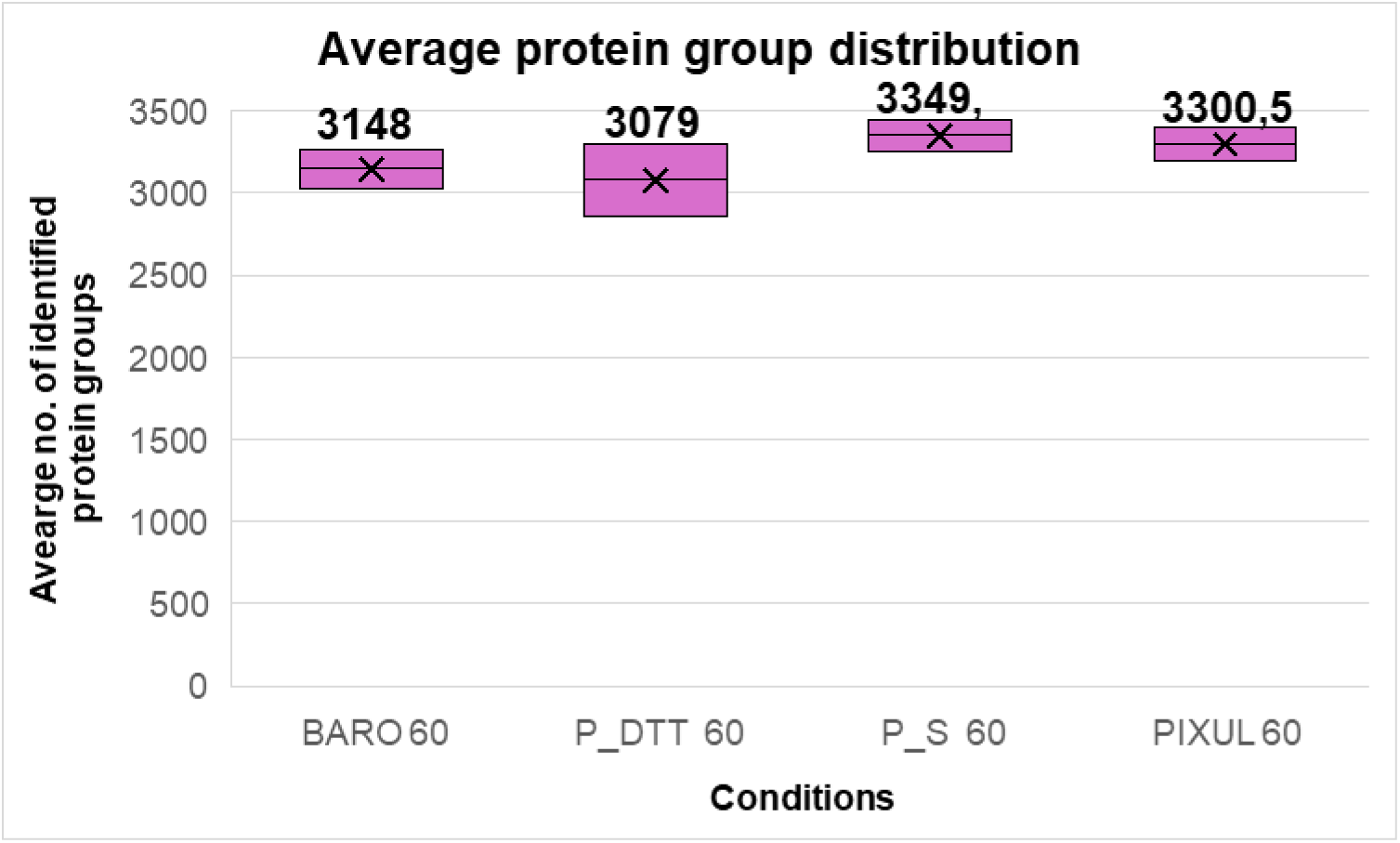
Box and whisker plot of the average protein groups identified. Graph shows the average number of identified protein groups, under the following conditions: Baro 60 (barocycler), P_DTT 60 (pixul with DTT), P_S 60 (pixul with sonication), PIXUL 60 (pixul only).

**Figure S5:**
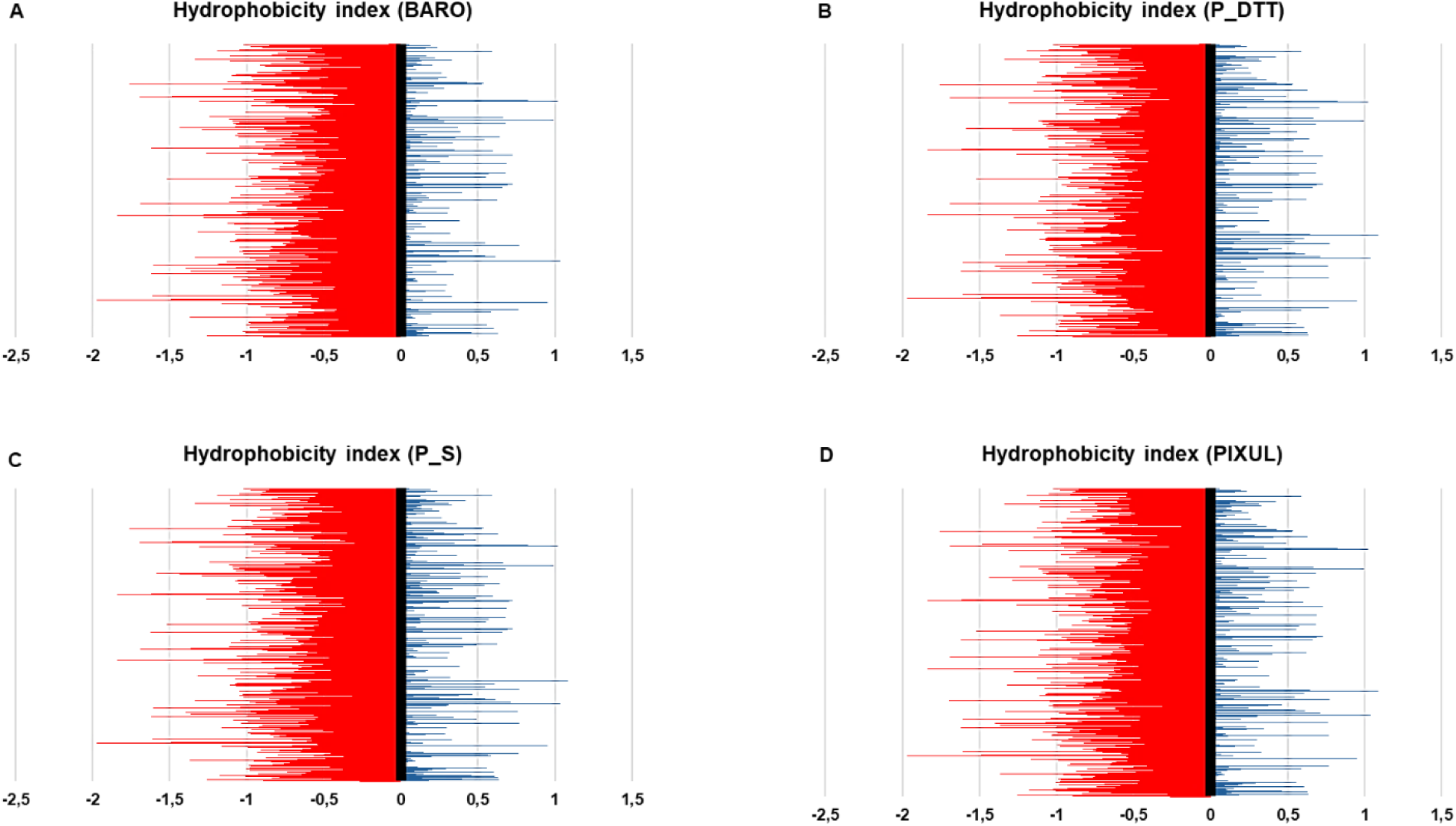
Hydrophobicity index of overlapping proteins from technical replicates of each condition: A: Baro (barocycler), B: P_DTT (pixul with DTT), C: P_S (Pixul with sonication), D: PIXUL (pixul only). Red indicates hydrophilic proteins while blue indicates hydrophobic proteins.

**Figure S6:**
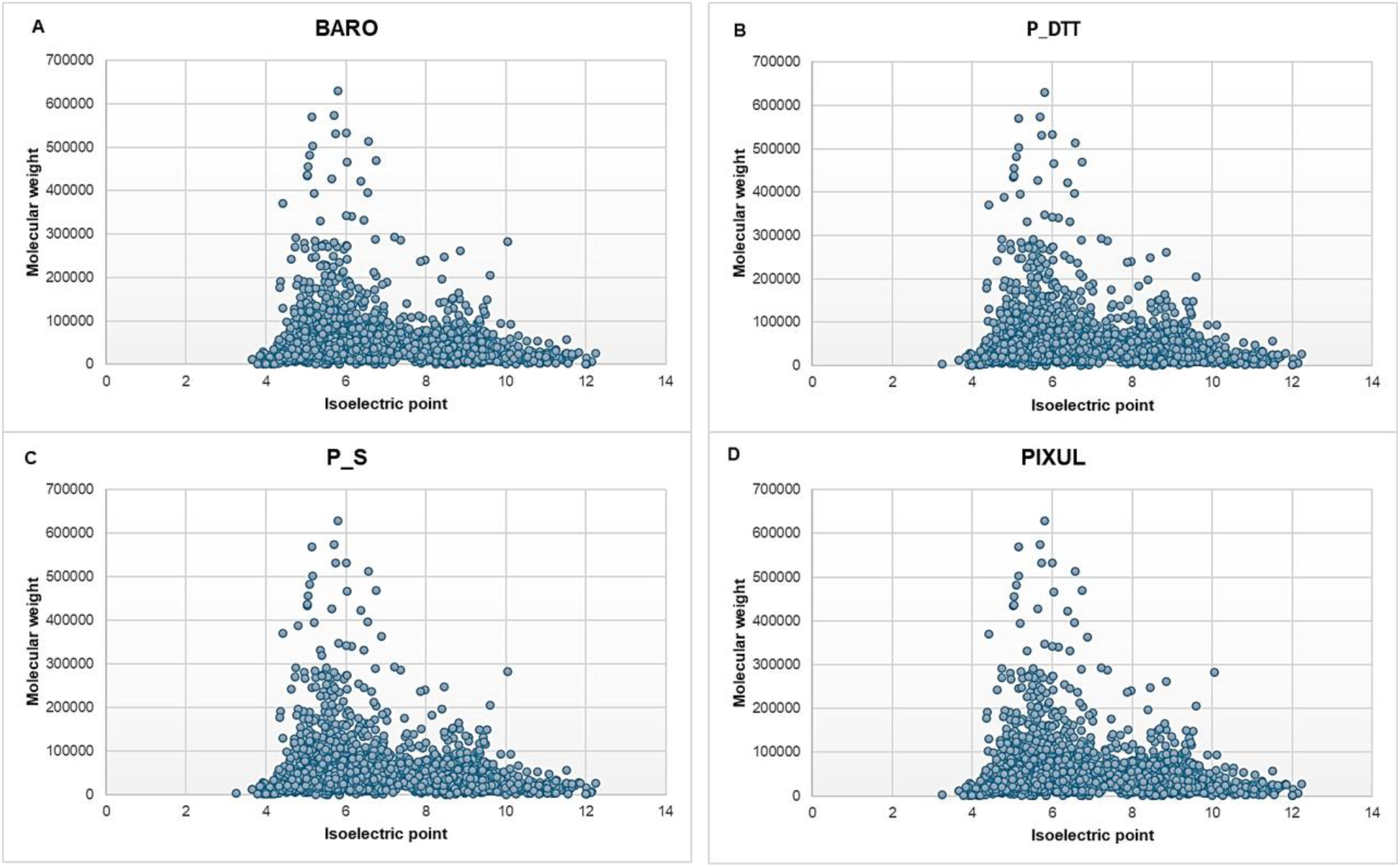
The distribution of the isoelectric point and molecular weight of proteins. The plot measures the PI and MW of overlapping proteins from technical replicates of each condition: A: Baro (barocycler), B: P_DTT (pixul with DTT), C: P_S (Pixul with sonication), D: PIXUL (pixul only).

**Figure S7:**
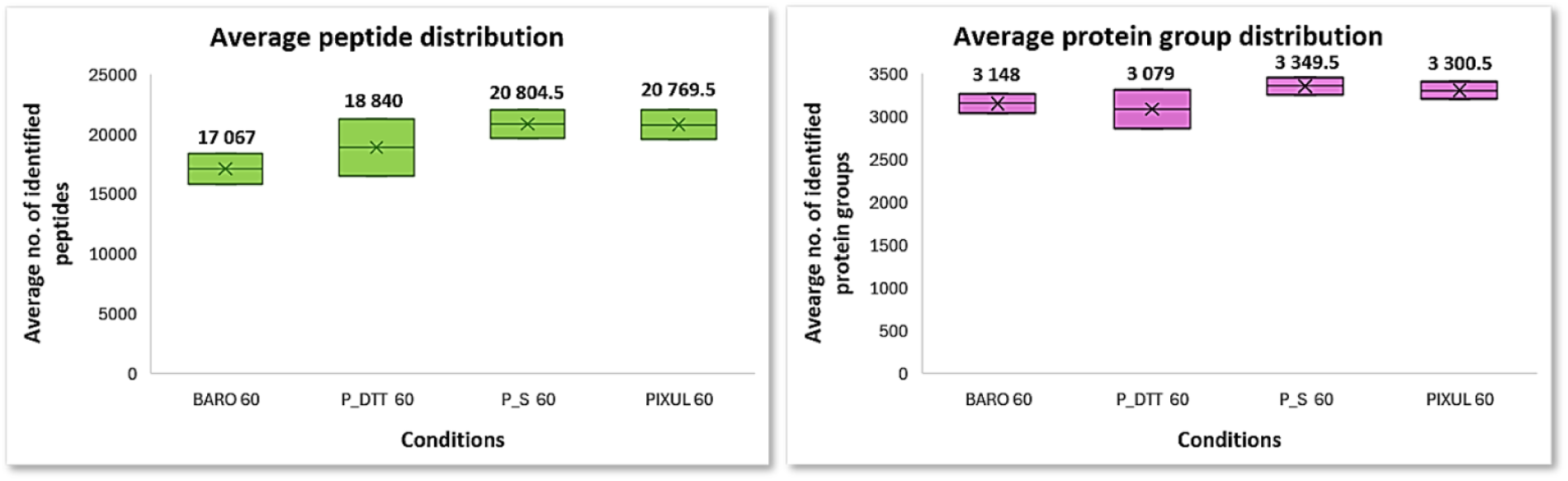
Box and whisker plot of the average peptide and protein groups identified. Graph shows the average number of identified protein groups, under the following conditions: Baro 60 (barocycler), P_DTT 60 (pixul with DTT), P_S 60 (pixul with sonication), PIXUL 60 (pixul only).

**Figure S8:**
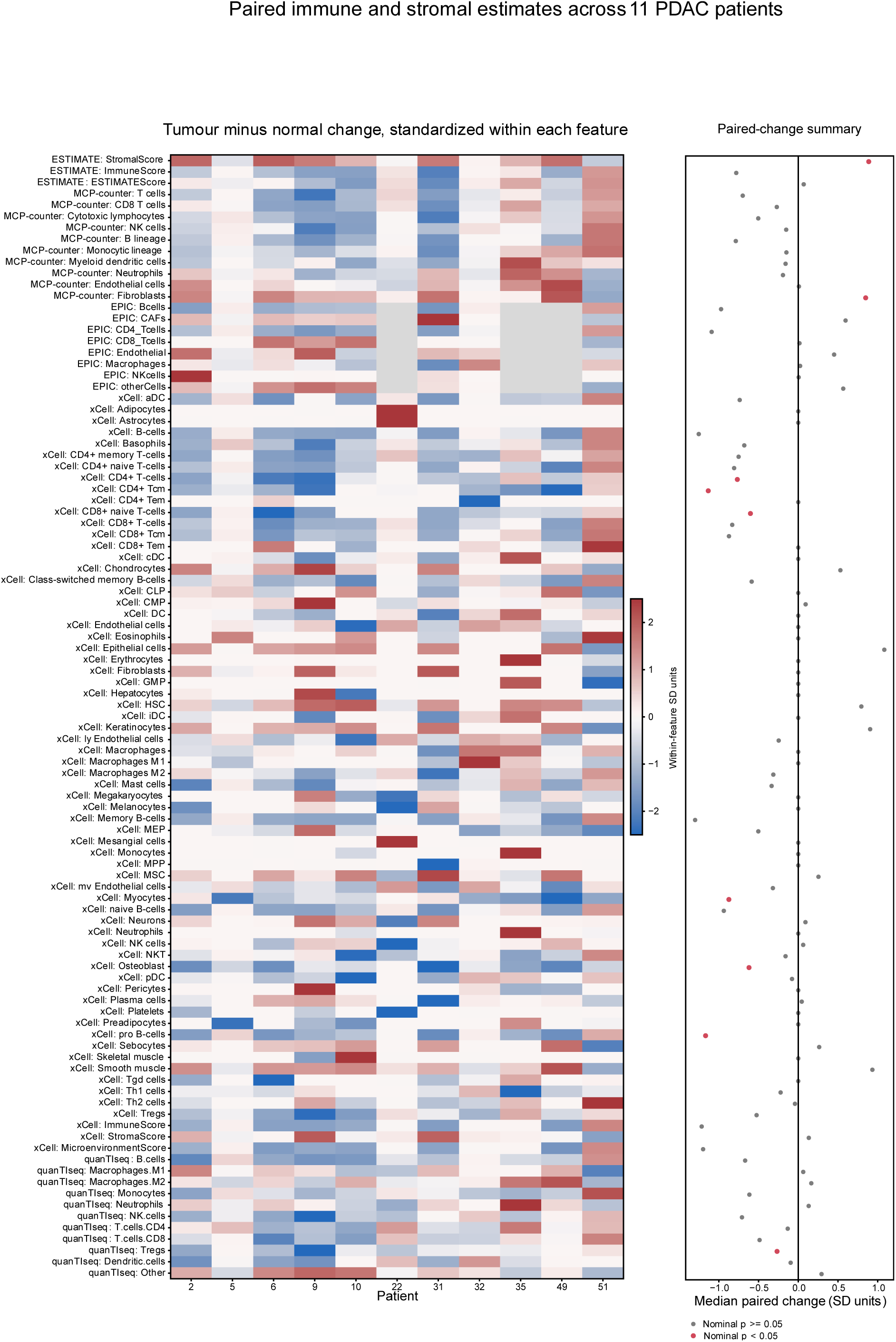
Paired immune and stromal comparisons in the 11 PDAC tumour–normal pairs with ESTIMATE, MCP-counter, EPIC, xCell and quanTIseq. Left, patient-level tumour − normal changes, row-standardised within each method–feature; right, median paired change in within-feature SD units, with red points indicating nominal p < 0.05 (paired Wilcoxon signed-rank test). EPIC (†) used the eight pairs in which both samples converged. No feature reached method-wise Benjamini–Hochberg FDR < 0.05.

**Figure S9:**
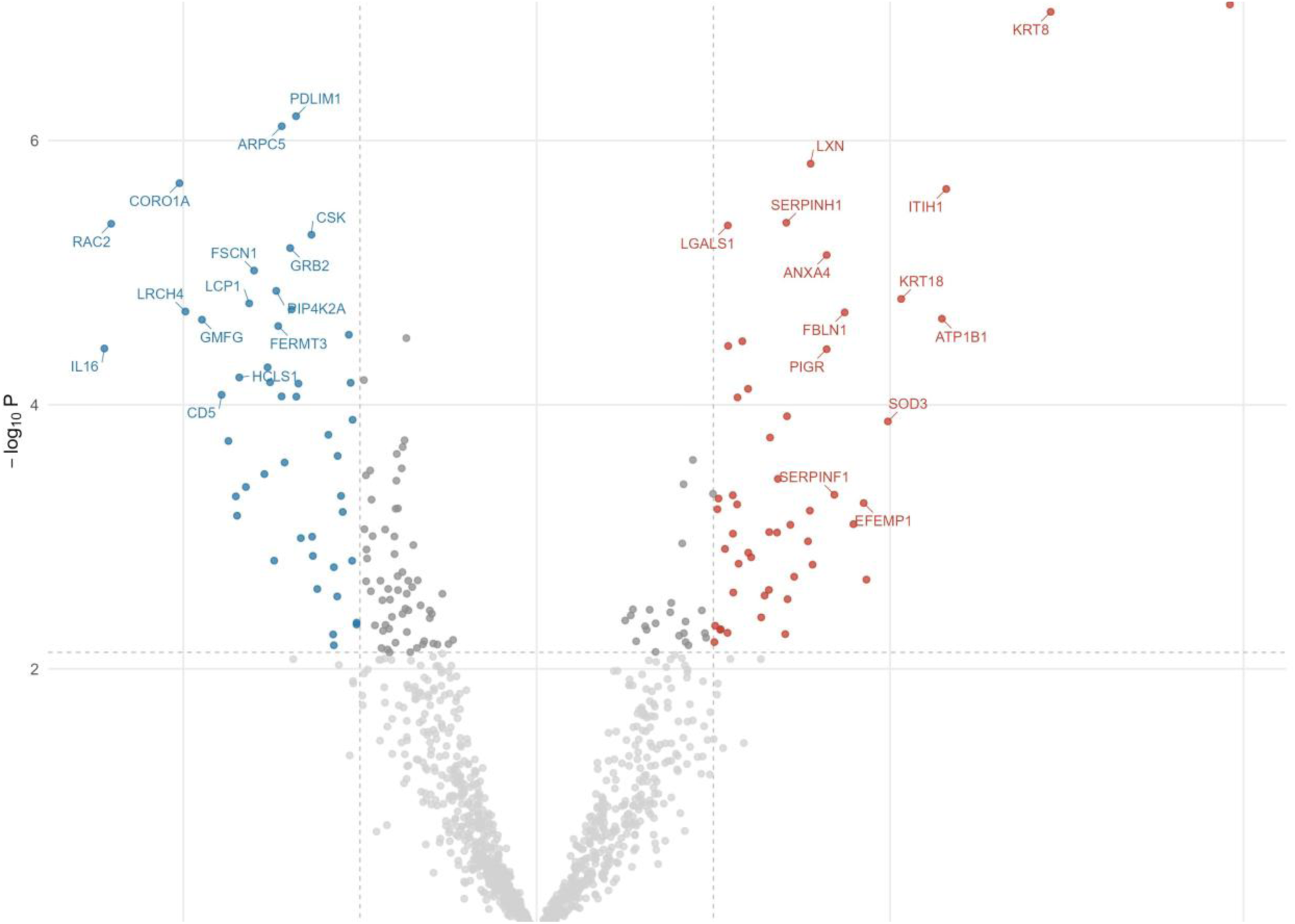
Proteomic differences between PDAC and normal adjacent tissues. Volcano plot showing dysregulated proteins between PDAC and normal adjacent tissues in the 19-patient proteomics cohort. Blue and red markers represent 46 downregulated and 51 upregulated proteins, respectively. Proteins are plotted according to their log₂ FC and −log₁₀ unadjusted p-value; proteins highlighted as differentially abundant were selected using Benjamini–Hochberg-adjusted p < 0.05 and |log₂ FC| > 1.

**Figure S10:**
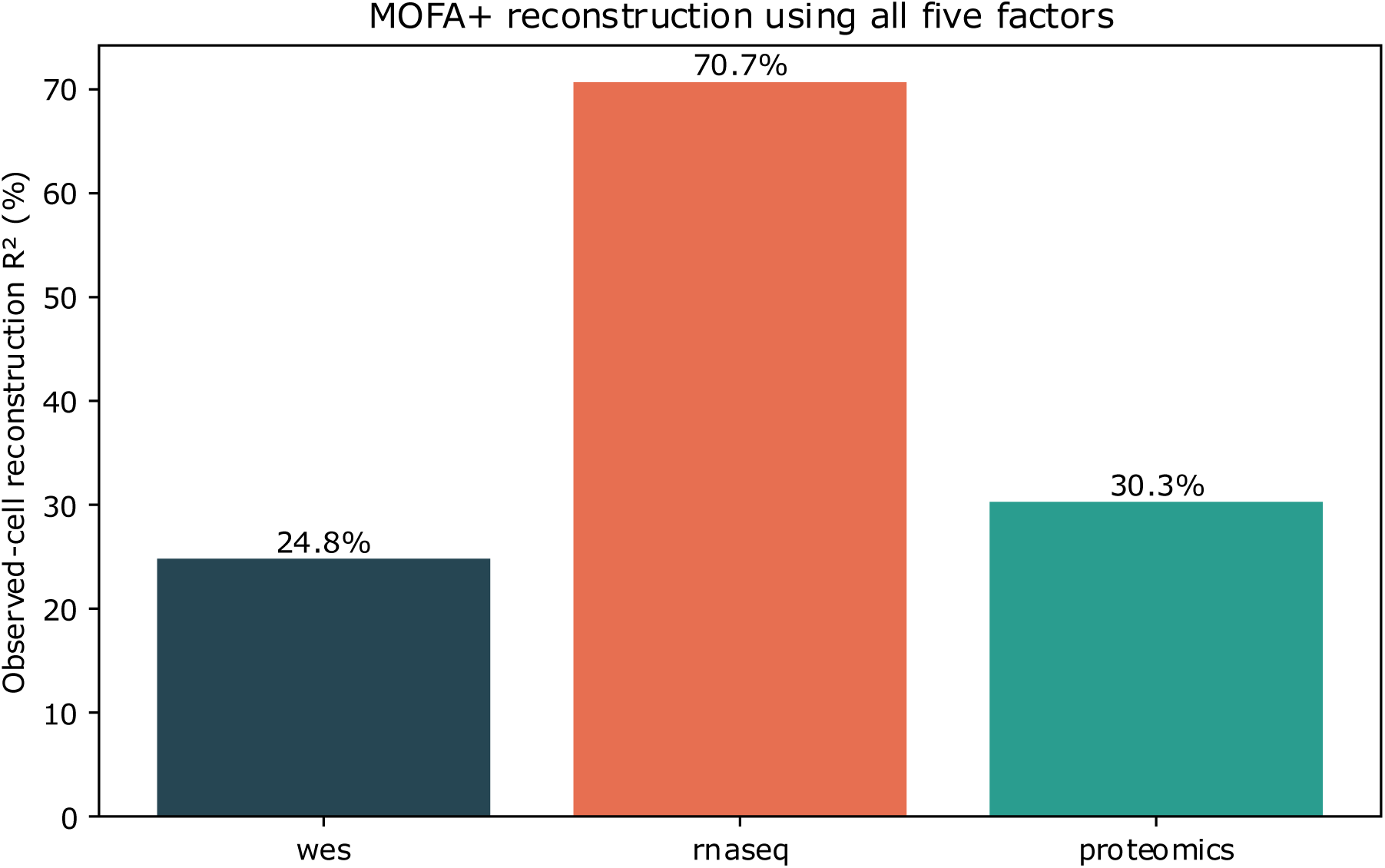
In-sample observed-cell total-model reconstruction R² (%) by data view using all five factors of the missing-aware MOFA+ model. R² = 100 × (1 − SSE/SST), computed over observed cells, where Ŷ = ZWᵀ; values are in-sample diagnostics, not held-out validation.

**Figure S11:**
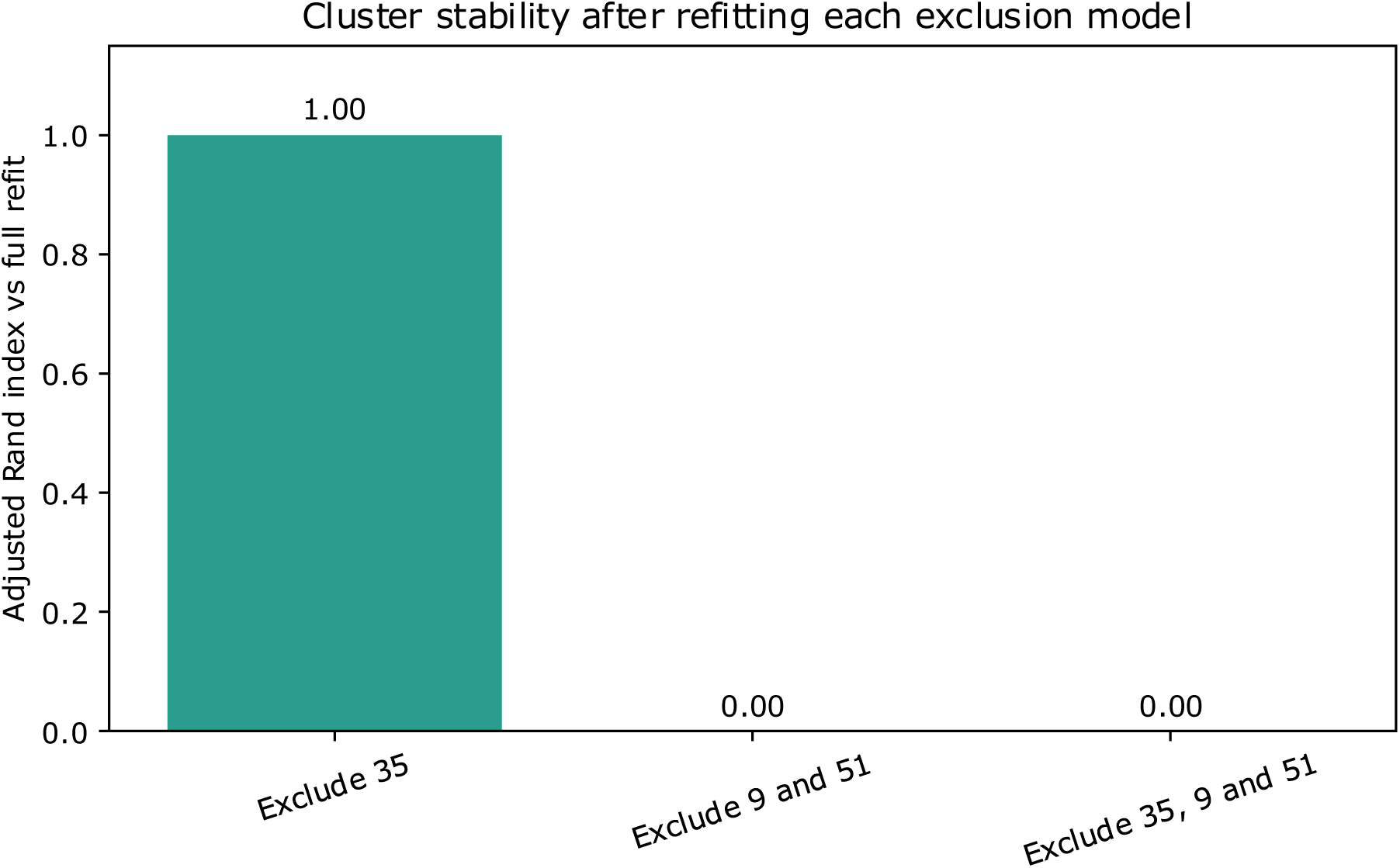
Cluster agreement after independently refitting the full MOFA+ model for each sample-exclusion scenario (patient 35; patients 9 and 51; all three). The adjusted Rand index relative to the full refit was 1.00 after excluding patient 35 and 0.00 in the other two scenarios.

**Figure S12:**
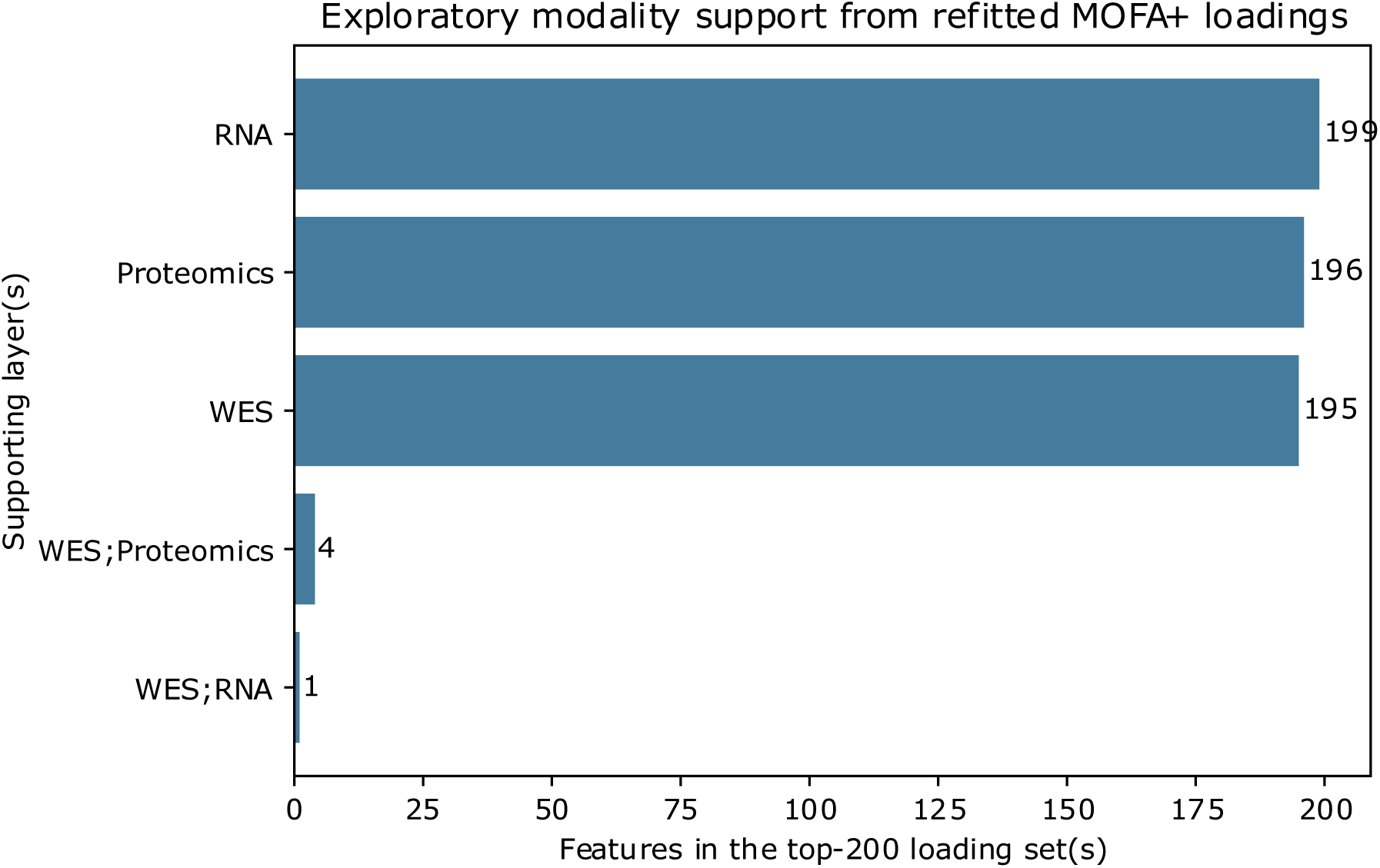
Modality combinations among the top 200 loading-ranked features per modality in the missing-aware MOFA+ refit; cross-layer support is not independent validation.

**Figure S13:**
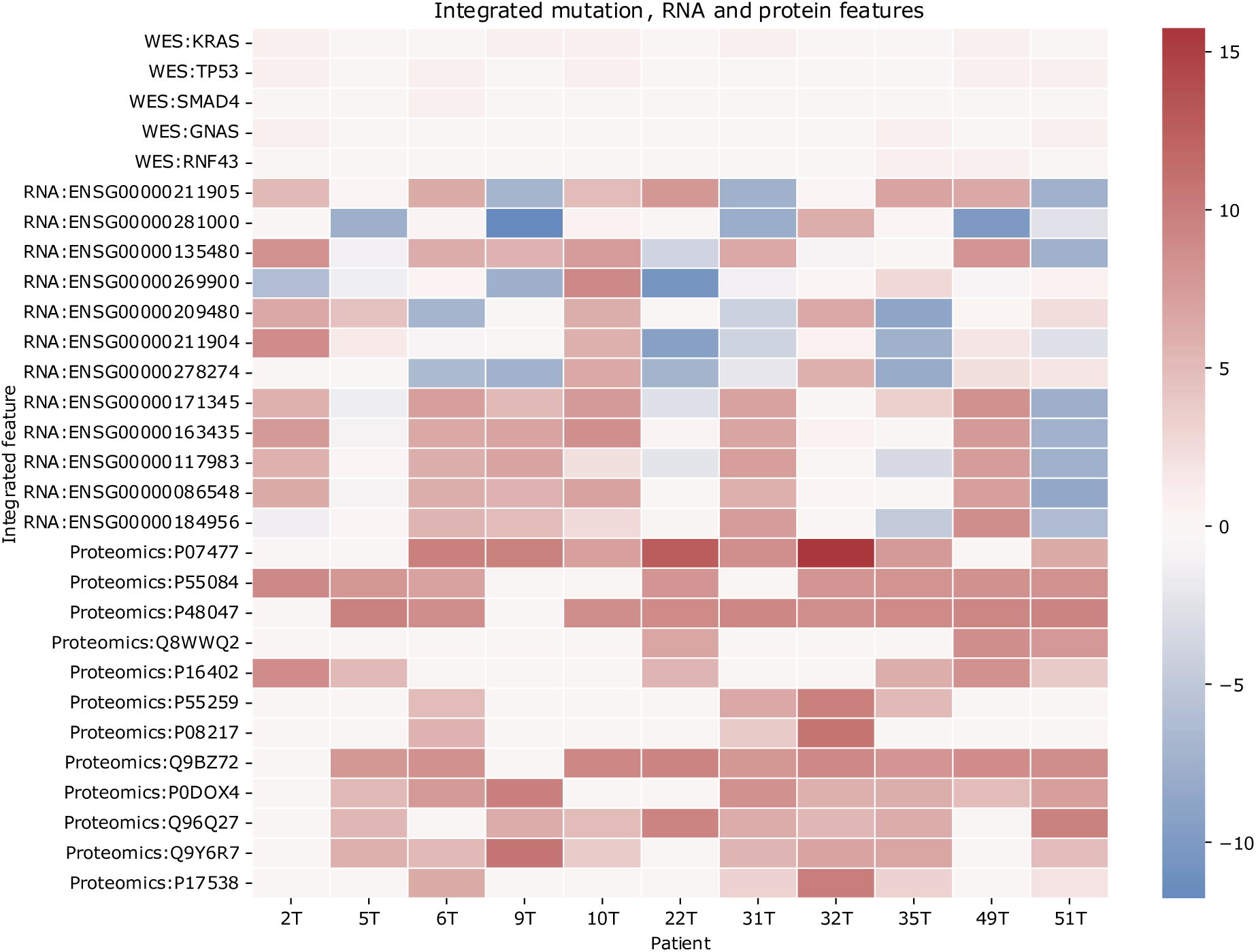
Integrated heatmap of recurrent driver mutations and high-variance RNA-response and proteomic features across the 11 PDAC patients (feature z-scores).

**Figure S14:**
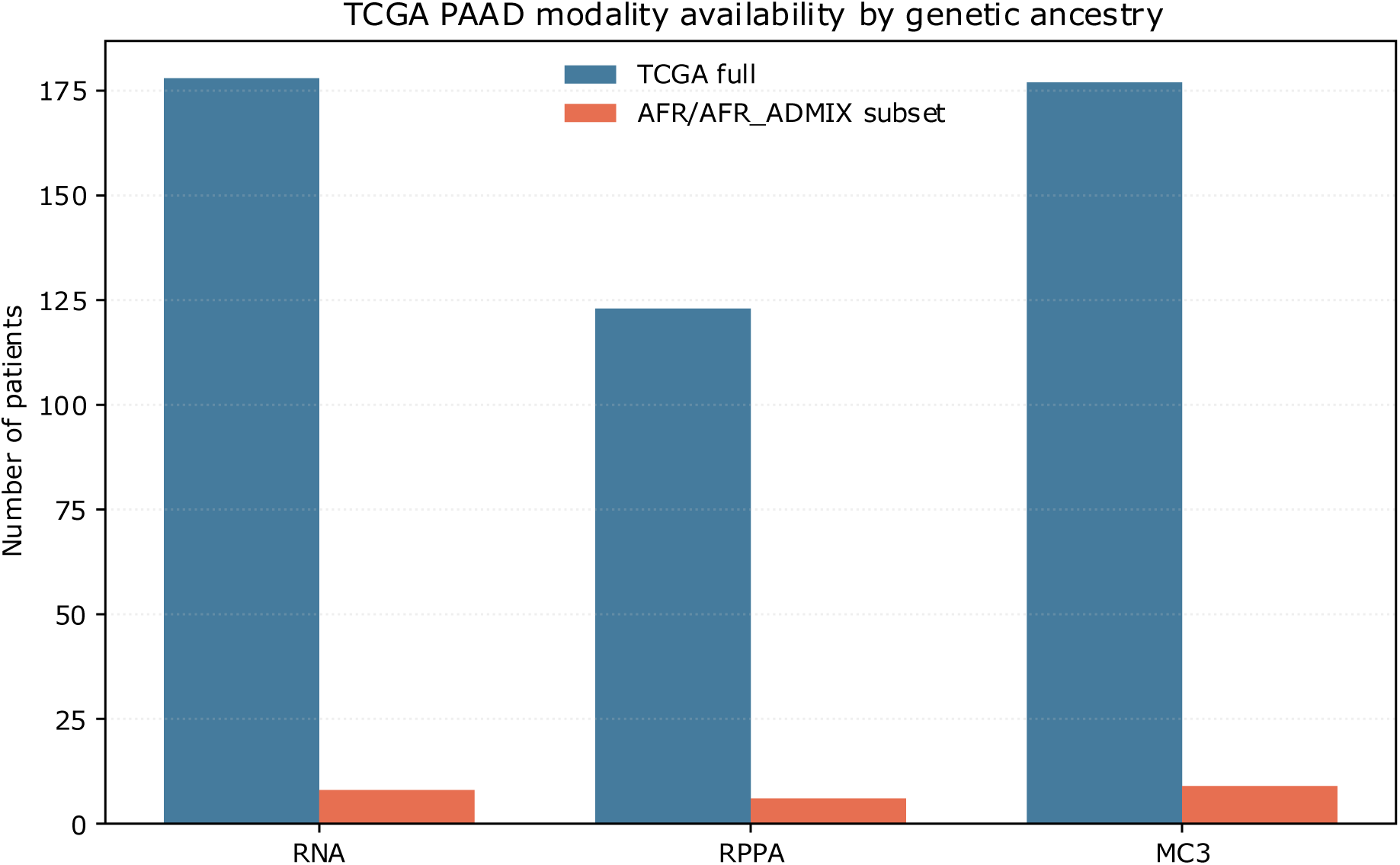
TCGA PAAD sample availability by modality (RNA, RPPA, MC3) in the full primary-tumour cohort and in the subset with African genetic ancestry (AFR or AFR_ADMIX).

**Figure S15:**
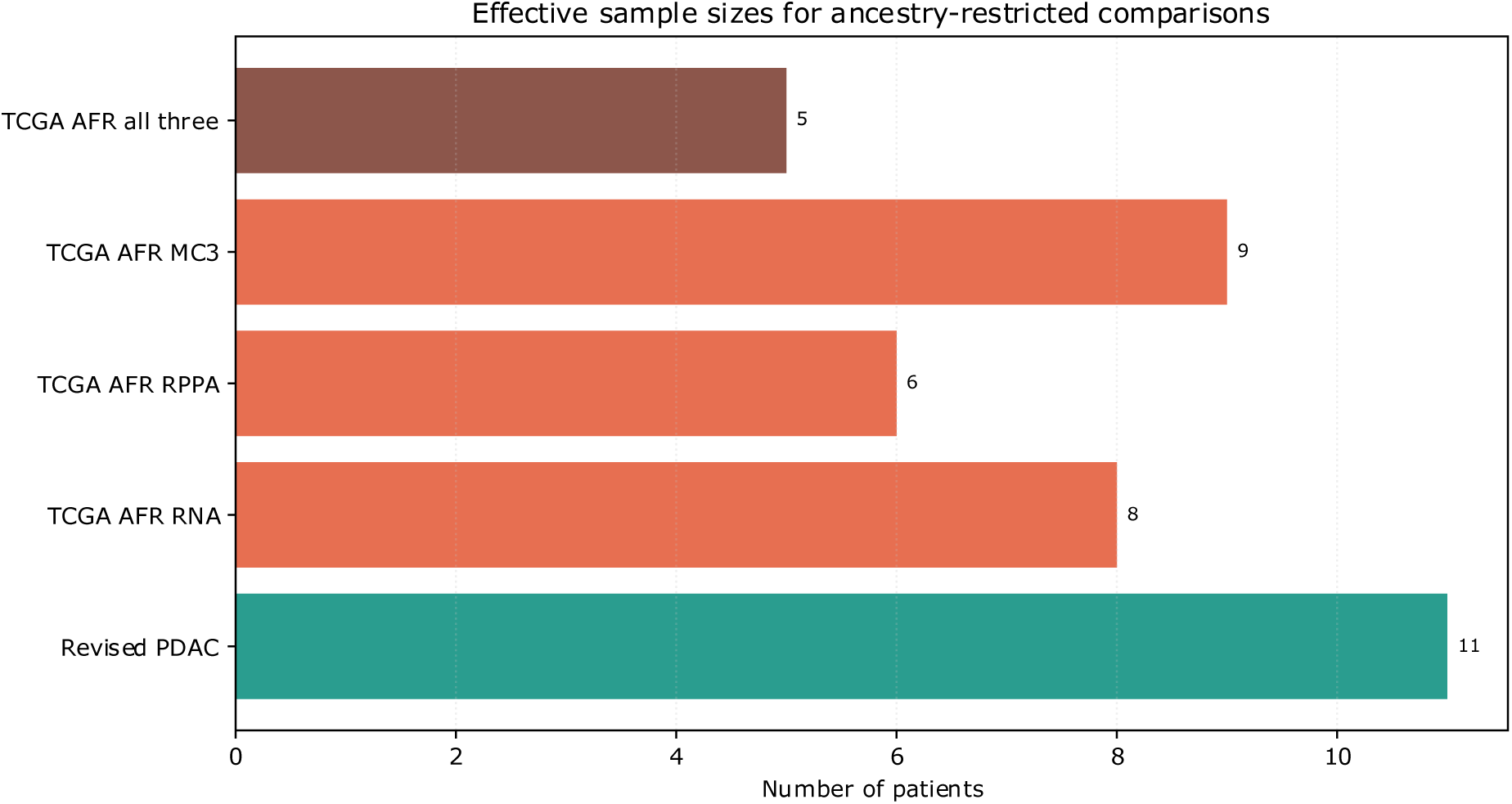
Effective sample sizes for ancestry-restricted comparisons. Only five TCGA PAAD patients with African genetic ancestry have RNA, RPPA and MC3 data.

## List of abbreviations

AFR: African genetic ancestry
AFR_ADMIX: African admixed genetic ancestry
BAM: Binary Alignment Map
BH: Benjamini-Hochberg
Bp: Base pairs
BWA-MEM: Burrows-Wheeler Aligner – Maximal Exact Matches
CPGR: Centre for Proteomic and Genomic Research
CV: Coefficient of variation
DEGs: Differentially expressed genes
DESeq2: Differential Expression analysis based on the DESeq2 R package
DIA: Data-independent acquisition
DIA-PASEF: Data-independent acquisition-parallel accumulation-serial fragmentation
DIN: DNA integrity number
DNA: Deoxyribonucleic acid
DTT: Dithiothreitol
DV200: Percentage of RNA fragments longer than 200 nucleotides
ECM: Extracellular matrix
EMT: Epithelial-mesenchymal transition
EPIC: Estimating the Proportion of Immune and Cancer cells
ESTIMATE: Estimation of STromal and Immune cells in MAlignant Tumor tissues using Expression data
FDR: False discovery rate
FC: Fold change
FFPE: Formalin-fixed paraffin-embedded
gDNA: Genomic DNA
GO: Gene Ontology
GSVA: Gene Set Variation Analysis
HILIC: Hydrophilic interaction liquid chromatography
HREC: Human Research Ethics Committee
IAA: Iodoacetamide
IGF: Insulin-like growth factor
KEGG: Kyoto Encyclopedia of Genes and Genomes
LC: Liquid chromatography
MC3: Multi-Center Mutation Calling in Multiple Cancers
MCP-counter: Microenvironment Cell Populations-counter
MMR: Mismatch repair
MOFA+: Multi-Omics Factor Analysis
MSI: Microsatellite instability
MSI-high: Microsatellite instability-high
MSI-intermediate: Microsatellite instability-intermediate
MSIsensor-pro: Microsatellite instability sensor-pro
MSS: Microsatellite stable
MS2: Tandem mass spectrometry (fragmentation stage)
m/z: Mass-to-charge ratio
NCBI: National Center for Biotechnology Information
NK: Natural killer
PAAD: Pancreatic adenocarcinoma
PCA: Principal component analysis
PD-1: Programmed cell death protein 1
PD-L1: Programmed death-ligand 1
PDAC: Pancreatic ductal adenocarcinoma
pI: Isoelectric point
QC: Quality control
RIN: RNA integrity number
RNA: Ribonucleic acid
RNA-seq: RNA sequencing
RPPA: Reverse-phase protein array
SDS: Sodium dodecyl sulphate
ssGSEA: Single-sample gene set enrichment analysis
TCGA: The Cancer Genome Atlas
TGF-β: Transforming growth factor beta
TIMS: Trapped ion mobility spectrometry
TME: Tumour microenvironment
TPM: Transcripts per million
VAF: Variant allele frequency
VEP: Variant Effect Predictor
VSN: Variance-stabilising normalisation
WES: Whole-exome sequencing

## Notes

### Competing Interest Statement

The authors have declared no competing interest.

### Author Declarations

The Human Research Ethics Committee (HREC) of the University of the Witwatersrand (M240755) gave ethical approval for this work.

## REFERENCES

1. Adamska A, Domenichini A, Falasca M. Pancreatic Ductal Adenocarcinoma: Current and Evolving Therapies. Int J Mol Sci. 2017;18:1338. 10.3390/ijms18071338

2. Siegel RL, Giaquinto AN, Jemal A. Cancer statistics, 2024. CA Cancer J Clin. 2024;74:12–49. 10.3322/caac.21820

3. Bray F, Laversanne M, Sung H, Ferlay J, Siegel RL, Soerjomataram I, et al. Global cancer statistics 2022: GLOBOCAN estimates of incidence and mortality worldwide for 36 cancers in 185 countries. CA Cancer J Clin. 2024;74:229–63. 10.3322/caac.21834

4. Bray F, Laversanne M, Sung H, Ferlay J, Siegel RL, Soerjomataram I, et al. Global cancer statistics 2022: GLOBOCAN estimates of incidence and mortality worldwide for 36 cancers in 185 countries. CA Cancer J Clin. 2024;74:229–63. 10.3322/caac.21834

5. Rawla P, Sunkara T, Gaduputi V. Epidemiology of Pancreatic Cancer: Global Trends, Etiology and Risk Factors. World J Oncol. 2019;10:10–27. 10.14740/wjon1166

6. Walter D, Schnitzbauer AA, Schulze F, Trojan J. The Diagnosis and Treatment of Ampullary Carcinoma. Dtsch Arzteblatt Int. 2023;120:729–35. 10.3238/arztebl.m2023.0195

7. Schneider G, Schmid RM. Genetic alterations in pancreatic carcinoma. Mol Cancer. 2003;2:15. 10.1186/1476-4598-2-15

8. Eser S, Schnieke A, Schneider G, Saur D. Oncogenic KRAS signalling in pancreatic cancer. Br J Cancer. Nature Publishing Group; 2014;111:817–22. 10.1038/bjc.2014.215

9. Murphy SJ, Hart SN, Lima JF, Kipp BR, Klebig M, Winters JL, et al. Genetic alterations associated with progression from pancreatic intraepithelial neoplasia to invasive pancreatic tumor. Gastroenterology. 2013;145:1098–1109.e1. 10.1053/j.gastro.2013.07.049

10. Pylayeva-Gupta Y, Lee KE, Hajdu CH, Miller G, Bar-Sagi D. Oncogenic Kras-induced GM-CSF production promotes the development of pancreatic neoplasia. Cancer Cell. 2012;21:836–47. 10.1016/j.ccr.2012.04.024

11. Tape CJ, Ling S, Dimitriadi M, McMahon KM, Worboys JD, Leong HS, et al. Oncogenic KRAS Regulates Tumor Cell Signaling via Stromal Reciprocation. Cell. 2016;165:910–20. 10.1016/j.cell.2016.03.029

12. Sherman MH, Beatty GL. Tumor Microenvironment in Pancreatic Cancer Pathogenesis and Therapeutic Resistance. Annu Rev Pathol. 2023;18:123–48. 10.1146/annurev-pathmechdis-031621-024600

13. Hartupee C, Nagalo BM, Chabu CY, Tesfay MZ, Coleman-Barnett J, West JT, et al. Pancreatic cancer tumor microenvironment is a major therapeutic barrier and target. Front Immunol [Internet]. Frontiers; 2024 [cited 2025 Mar 26];15. 10.3389/fimmu.2024.1287459

14. Biel TG, Petrovskaya S, Mascia F, Ju T, Fashoyin-Aje L, Herremans KM, et al. Transcriptomic analysis of pancreatic adenocarcinoma specimens obtained from Black and White patients. PloS One. 2023;18:e0281182. 10.1371/journal.pone.0281182

15. Cao L, Huang C, Cui Zhou D, Hu Y, Lih TM, Savage SR, et al. Proteogenomic characterization of pancreatic ductal adenocarcinoma. Cell. 2021;184:5031–5052.e26. 10.1016/j.cell.2021.08.023

16. Nweke EE, Naicker P, Aron S, Stoychev S, Devar J, Tabb DL, et al. SWATH-MS based proteomic profiling of pancreatic ductal adenocarcinoma tumours reveals the interplay between the extracellular matrix and related intracellular pathways. PloS One. 2020;15:e0240453. 10.1371/journal.pone.0240453

17. Yu B, Shao S, Ma W. Frontiers in pancreatic cancer on biomarkers, microenvironment, and immunotherapy. Cancer Lett. 2025;610:217350. 10.1016/j.canlet.2024.217350

18. El Jaddaoui I, Allali I, Sehli S, Ouldim K, Hamdi S, Al Idrissi N, et al. Cancer Omics in Africa: Present and Prospects. Front Oncol. 2020;10:606428. 10.3389/fonc.2020.606428

19. McLaren W, Gil L, Hunt SE, Riat HS, Ritchie GRS, Thormann A, et al. The Ensembl Variant Effect Predictor. Genome Biol. 2016;17:122. 10.1186/s13059-016-0974-4

20. Jia P, Yang X, Guo L, Liu B, Lin J, Liang H, et al. MSIsensor-pro: Fast, Accurate, and Matched-normal-sample-free Detection of Microsatellite Instability. Genomics Proteomics Bioinformatics. 2020;18:65–71. 10.1016/j.gpb.2020.02.001

21. Patro R, Duggal G, Love MI, Irizarry RA, Kingsford C. Salmon provides fast and bias-aware quantification of transcript expression. Nat Methods. 2017;14:417–9. 10.1038/nmeth.4197

22. Love MI, Huber W, Anders S. Moderated estimation of fold change and dispersion for RNA-seq data with DESeq2. Genome Biol. 2014;15:550. 10.1186/s13059-014-0550-8

23. Kuleshov MV, Jones MR, Rouillard AD, Fernandez NF, Duan Q, Wang Z, et al. Enrichr: a comprehensive gene set enrichment analysis web server 2016 update. Nucleic Acids Res. 2016;44:W90–97. 10.1093/nar/gkw377

24. Yoshihara K, Shahmoradgoli M, Martínez E, Vegesna R, Kim H, Torres-Garcia W, et al. Inferring tumour purity and stromal and immune cell admixture from expression data. Nat Commun. 2013;4:2612. 10.1038/ncomms3612

25. Becht E, Giraldo NA, Lacroix L, Buttard B, Elarouci N, Petitprez F, et al. Estimating the population abundance of tissue-infiltrating immune and stromal cell populations using gene expression. Genome Biol. 2016;17:218. 10.1186/s13059-016-1070-5

26. Racle J, de Jonge K, Baumgaertner P, Speiser DE, Gfeller D. Simultaneous enumeration of cancer and immune cell types from bulk tumor gene expression data. eLife. 6:e26476. 10.7554/eLife.26476

27. Aran D, Hu Z, Butte AJ. xCell: digitally portraying the tissue cellular heterogeneity landscape. Genome Biol. 2017;18:220. 10.1186/s13059-017-1349-1

28. Finotello F, Mayer C, Plattner C, Laschober G, Rieder D, Hackl H, et al. Molecular and pharmacological modulators of the tumor immune contexture revealed by deconvolution of RNA-seq data. Genome Med. 2019;11:34. 10.1186/s13073-019-0638-6

29. Mar D, Babenko IM, Zhang R, Noble WS, Denisenko O, Vaisar T, et al. A High-Throughput PIXUL-Matrix-Based Toolbox to Profile Frozen and Formalin-Fixed Paraffin-Embedded Tissues Multiomes. Lab Investig J Tech Methods Pathol. 2024;104:100282. 10.1016/j.labinv.2023.100282

30. Croft D, Mundo AF, Haw R, Milacic M, Weiser J, Wu G, et al. The Reactome pathway knowledgebase. Nucleic Acids Res. 2014;42:D472–477. 10.1093/nar/gkt1102

31. Argelaguet R, Arnol D, Bredikhin D, Deloro Y, Velten B, Marioni JC, et al. MOFA+: a statistical framework for comprehensive integration of multi-modal single-cell data. Genome Biol. 2020;21:111. 10.1186/s13059-020-02015-1

32. Carrot-Zhang J, Chambwe N, Damrauer JS, Knijnenburg TA, Robertson AG, Yau C, et al. Comprehensive Analysis of Genetic Ancestry and Its Molecular Correlates in Cancer. Cancer Cell. 2020;37:639–654.e6. 10.1016/j.ccell.2020.04.012

33. Raphael BJ, Hruban RH, Aguirre AJ, Moffitt RA, Yeh JJ, Stewart C, et al. Integrated Genomic Characterization of Pancreatic Ductal Adenocarcinoma. Cancer Cell. 2017;32:185–203.e13. 10.1016/j.ccell.2017.07.007

34. Hu ZI, Shia J, Stadler ZK, Varghese AM, Capanu M, Salo-Mullen E, et al. Evaluating Mismatch Repair Deficiency in Pancreatic Adenocarcinoma: Challenges and Recommendations. Clin Cancer Res Off J Am Assoc Cancer Res. 2018;24:1326–36. 10.1158/1078-0432.CCR-17-3099

35. Buthelezi S, Elebo N, Naicker P, Mokoena R, Dubazana S, Govender I, et al. Proteomic Profiling of Extracellular Vesicle-Enriched Plasma Using Mag-Net for Biomarker Discovery in Pancreatic Ductal Adenocarcinoma. J Proteome Res. 2026; 10.1021/acs.jproteome.6c00172

36. Moffitt RA, Marayati R, Flate EL, Volmar KE, Loeza SGH, Hoadley KA, et al. Virtual microdissection identifies distinct tumor– and stroma-specific subtypes of pancreatic ductal adenocarcinoma. Nat Genet. 2015;47:1168–78. 10.1038/ng.3398

37. Bailey P, Chang DK, Nones K, Johns AL, Patch A-M, Gingras M-C, et al. Genomic analyses identify molecular subtypes of pancreatic cancer. Nature. 2016;531:47–52. 10.1038/nature16965

38. Karamitopoulou E. Tumour microenvironment of pancreatic cancer: immune landscape is dictated by molecular and histopathological features. Br J Cancer. Nature Publishing Group; 2019;121:5–14. 10.1038/s41416-019-0479-5

39. Gay LJ, Felding-Habermann B. Contribution of platelets to tumour metastasis. Nat Rev Cancer. 2011;11:123–34. 10.1038/nrc3004

40. DeNardo DG, Ruffell B. Macrophages as regulators of tumour immunity and immunotherapy. Nat Rev Immunol. 2019;19:369–82. 10.1038/s41577-019-0127-6

41. Bachmann M, Su B, Rahikainen R, Hytönen VP, Wu J, Wehrle-Haller B. ConFERMing the role of talin in integrin activation and mechanosignaling. J Cell Sci. 2023;136:jcs260576. 10.1242/jcs.260576

42. Yachida S, Iacobuzio-Donahue CA. The Pathology and Genetics of Metastatic Pancreatic Cancer. Arch Pathol Lab Med. 2009;133:413–22. 10.5858/133.3.413

43. Zhou J-Y, Dann GP, Shi T, Wang L, Gao X, Su D, et al. Simple sodium dodecyl sulfate-assisted sample preparation method for LC-MS-based proteomics applications. Anal Chem. 2012;84:2862–7. 10.1021/ac203394r

44. Bugyi F, Turiák L, Drahos L, Tóth G. Optimization of reversed-phase solid-phase extraction for shotgun proteomics analysis. J Mass Spectrom. 2023;58:e4965. 10.1002/jms.4965

